# Effectiveness of adjuvanted RSVPreF3 vaccine against RSV hospitalizations across two seasons among older adults with COPD

**DOI:** 10.64898/2026.12.15.26369942

**Authors:** Fonseca Maria João, Bratković Stanislava, Çolak Yunus, Helleberg Marie, Vestbo Jørgen, Burns Sara, Spanggaard Maria, Løwe Lundgren Kasper, Gkalapi Foteini, Theiss-Nyland Katherine

**Affiliations:** GSK, Lisbon, Portugal; GSK, Copenhagen, Denmark; Department of Respiratory Medicine and the Copenhagen General Population Study, Copenhagen University Hospital – Herlev and Gentofte, Copenhagen, Denmark; Department of Infectious Diseases and Center of Excellence for Health, Immunity and Infections, Rigshospitalet – Copenhagen University Hospital, Copenhagen, Denmark; University of Manchester, Manchester, United Kingdom; GSK, Boston, MA, United States; EY Parthenon, Copenhagen, Denmark; GSK, Athens, Greece; GSK, London, United Kingdom

**Keywords:** (4-6, listed in alphabetical order): Adjuvanted RSVPreF3, vaccine, COPD, LRTD, RSV, older adults

## Abstract

**Background:** Older adults with chronic obstructive pulmonary disease (COPD) are at increased risk of severe respiratory syncytial virus (RSV) disease. We evaluated adjuvanted RSVPreF3 vaccine effectiveness against RSV hospitalizations and other RSV-specific outcomes across two seasons among adults with COPD.

**Research design and methods:** In a nationwide Danish cohort study, we included adults aged ≥60 years with COPD vaccinated with adjuvanted RSVPreF3 during the 2024/25 or 2025/26 RSV seasons. They were matched 1:4 to unvaccinated comparators using exact and propensity score matching. Cox proportional hazards models were used to assess effectiveness against outcomes using hazard ratios. Incidence rate ratios were used when <5 events occurred.

**Results:** The two-season analysis included 7,447 vaccinated and 29,788 matched unvaccinated individuals, median follow-up time was 538 and 495 days, respectively. Across two seasons, vaccine effectiveness against RSV-coded hospitalization was 80.4% (95% confidence interval 51.5 to 92.1). Effectiveness against RSV-positive laboratory test was 70.8% (51.8 to 82.3). Effectiveness against all-cause hospitalization with an RSV-positive laboratory test was 69.9% (47.7 to 82.7).

**Conclusions:** In adults aged ≥60 years with COPD, adjuvanted RSVPreF3 vaccine demonstrated substantial real-world effectiveness against RSV hospitalization and other RSV-specific outcomes across two RSV seasons, supporting RSV vaccination in this high-risk population.

**Graphical abstract:** 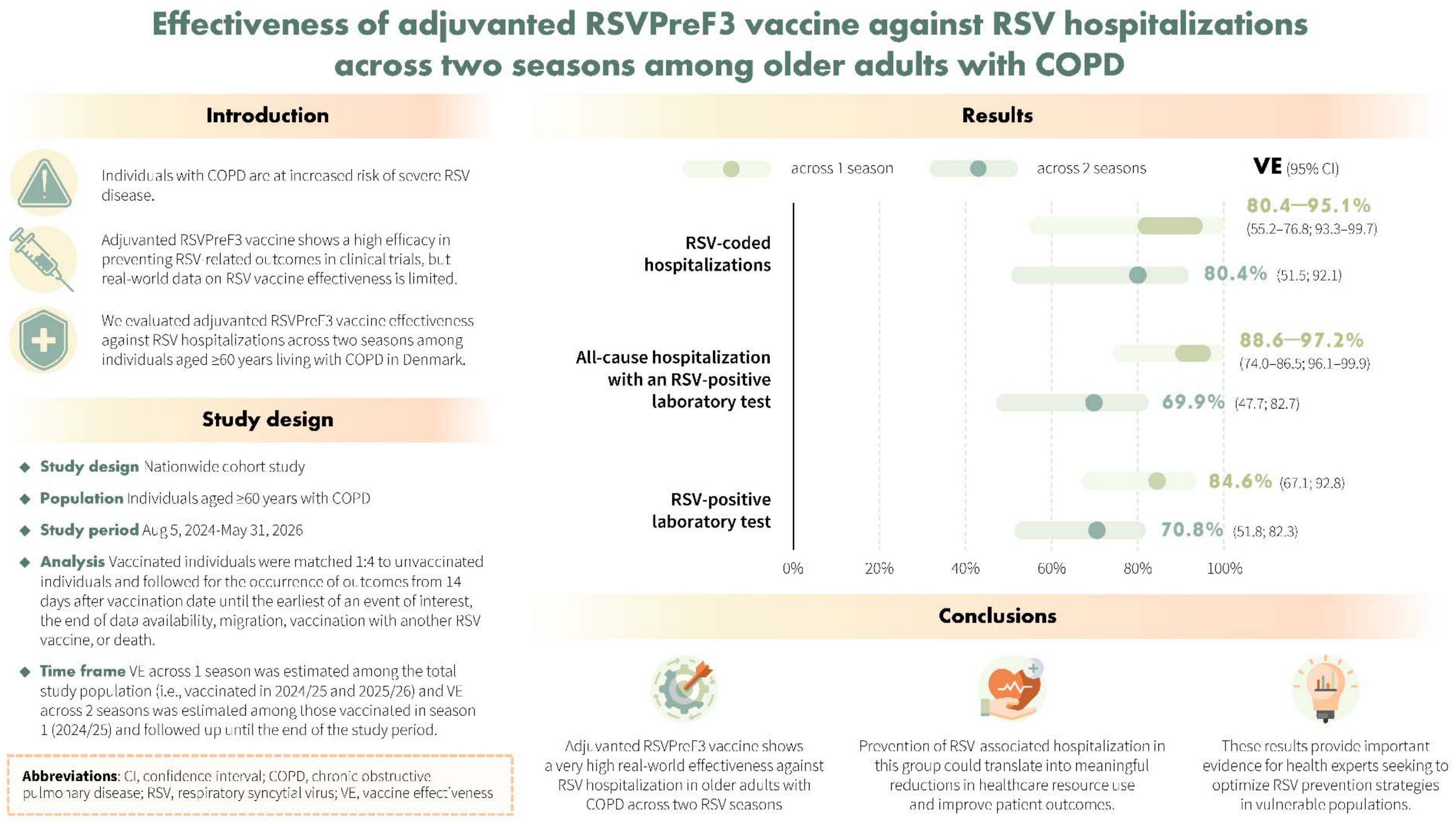

**Plain language summary:** *Why was the study done:*

- Respiratory syncytial virus (RSV) is a common virus that can cause serious respiratory illness in older adults.
- An RSV infection can be serious for patients with chronic obstructive pulmonary disease (COPD), increasing their risk of flare-ups, hospitalization, and even death.
- Vaccination with adjuvanted RSVPreF3 is approved for adults to prevent the most serious forms of RSV.
- Denmark started conditionally reimbursing the cost of this vaccine for people aged 60 years and older with COPD.
- Clinical trials showed the vaccine works well, but there is limited information about how well it works in everyday clinical practice.

*What the researchers did and found:*

- We used nationwide health records in Denmark to compare patients with COPD who received the adjuvanted RSVPreF3 vaccine with similar patients with COPD who did not receive any RSV vaccine across two RSV seasons.
- We looked for RSV-related hospital stays using several ways to define an RSV hospitalization, and also using lab test results.
- Vaccinated patients had fewer RSV-related hospitalizations and fewer RSV-positive tests than unvaccinated patients. Results stayed consistent when we tested different approaches.

*What the results mean:*

- In routine care, the adjuvanted RSVPreF3 vaccine helped protect older patients with COPD from being hospitalized with RSV across two winter seasons.

*Objective influence on the wider field:*

- This study adds evidence from a nationwide setting that adjuvanted RSVPreF3 vaccination can reduce serious RSV illness in a high-risk group.
- It can help decision makers and clinicians plan RSV prevention strategies for older patients with COPD.

## 1. Introduction

Respiratory syncytial virus (RSV) is a major cause of acute respiratory infection (ARI) and hospitalization among older adults worldwide [1,2]. Its burden is often underestimated, due to symptoms overlapping with those of other respiratory infections, poor awareness, and inconsistent screening practices [3,4]. Nevertheless, RSV causes significant morbidity and mortality in older adults, with hospitalization rates nearing 157 per 100,000 person-years and in-hospital mortality rates reaching 7.1% in adults aged ≥60 years in industrialized countries [3].

Individuals with chronic conditions, such as chronic obstructive pulmonary disease (COPD), are considered at increased risk of severe RSV disease [1,5,6]. Adults with COPD were found to be more likely to need an hospitalization after contracting RSV than adults without COPD [6]. Studies have demonstrated a 10-fold increase in RSV hospitalization rate among adults with COPD compared with those without COPD [6,7]. In addition, the risk of COPD exacerbations following RSV infection was 3-fold higher compared with patients with COPD not exposed to RSV [8]. Moreover, compared with adults contracting coronavirus disease 2019 (COVID-19) or influenza, adults with RSV experienced more exacerbations of their chronic lung diseases, including COPD [9].

As there is no specific treatment for RSV, therapy usually relies on alleviating symptoms such as obstructed airways, using mucolytics, bronchodilators, and anti-inflammatory agents [10,11]. In 2023, the first RSV vaccines were approved for adults aged ≥60 years, marking the first opportunity for prevention in adults[12]. Currently, in the European union, three vaccines are available in adults for the prevention of RSV: the recombinant, adjuvanted RSV prefusion F protein-based vaccine (adjuvanted RSVPreF3, AREXVY, GSK)[13], the stabilized prefusion F protein-based vaccine (ABRYSVO, Pfizer)[14], and the RSV mRNA vaccine (mRESVIA, Moderna)[15]. Several European countries have introduced partial reimbursement or targeted vaccination programs for older adults with certain chronic conditions [16]. In August 2024, Denmark granted conditional reimbursement for adjuvanted RSVPreF3 vaccine for adults aged ≥60 years with COPD, recognizing the heightened risk in this population [17].

While clinical trials demonstrated high efficacy of adjuvanted RSVPreF3 vaccine in preventing RSV-related lower respiratory tract disease (LRTD) and RSV-ARI [18–20], including sustained protection against RSV-LRTD across three RSV seasons [19,20], evidence of RSV vaccine effectiveness in routine clinical practice remain limited, especially outside the United States (US). We previously showed that during the first season following the introduction of conditional reimbursement in Denmark, adjuvanted RSVPreF3 vaccine demonstrated a 100% effectiveness against RSV-coded hospitalization with lower incidence rates of other RSV-related outcomes among vaccinated individuals [21]. As an additional season of data has recently become available, it is important to assess the impact of adjuvanted RSVPreF3 vaccine across two seasons and to evaluate its effectiveness across a broader range of endpoints.

Understanding the impact of adjuvanted RSVPreF3 vaccine in routine clinical practice is critical to inform public health strategies and to optimize vaccination programs for populations at increased risk. This study aimed to address these knowledge gaps by evaluating the effectiveness of adjuvanted RSVPreF3 vaccine against RSV hospitalizations and other RSV-specific endpoints across two seasons among individuals aged ≥60 years with COPD and exploring the health care resource use rates among vaccinated and unvaccinated.

## 2. Patients and methods

### 2.1 Study design and setting

We assembled a nationwide cohort using data from linked national health registers covering the entire adult population of Denmark, which provided comprehensive information on vaccination history, hospitalizations, health care utilization, and sociodemographic characteristics of participants. Uptake of adjuvanted RSVPreF3 was assessed during two RSV seasons [from August 2024 to April 2025 and from August 2025 to April 2026 (inclusion period)] in individuals aged ≥60 years with COPD in Denmark. Each vaccinated individual was matched 1:4 to unvaccinated individuals selected from the study population who, at the time of matching, had not received any RSV vaccine. The date of adjuvanted RSVPreF3 vaccination was defined as the index date and matched unvaccinated individuals were assigned the same index date as their matched vaccinated counterparts. Individuals were followed for the occurrence of outcomes from 14 days after the index date until the earliest of an event of interest, the end of data availability (May 31, 2026), migration, vaccination with another RSV vaccine, or death.

### 2.2 Study population

The study population included all individuals aged ≥60 years with COPD in Denmark during the seasons 2024/25 and 2025/26. COPD diagnoses were determined through registrations in the Danish National Patient Register and the National Prescription Register. Individuals were considered to have COPD if they had a hospital contact recorded with International Classification of Diseases, Tenth Revision (ICD-10) code J44 as the primary or secondary diagnosis code and/or if they had ≥2 purchases of prescription medication recorded in the National Prescription Register commonly used in the treatment of COPD (Anatomical Therapeutic Chemical [ATC] codes: R03AC18, R03AC19, R03AL02, R03AL03, R03AL04, R03AL05, R03AL06, R03AL07, R03AL08, R03AL11, R03BB05, R03BB06, or R03BB07), on two different days.

Individuals with contradictory information regarding their vaccination status in the Vaccination Register and in the National Prescription Register were excluded from the study.

### 2.3 Data sources

The Vaccination Register provides a comprehensive access to vaccination information to health care professionals and citizens. It was used to identify individuals vaccinated with the adjuvanted RSVPreF3 vaccine, other RSV vaccines, and non-RSV vaccines used for assessment of baseline characteristics and matching. The National Prescription Register contains information on filled prescription drugs captured through ATC codes and was used to identify prescription medication use for baseline characteristics and clinical outcomes. The Danish National Patient Register collects administrative data and information on diagnoses, treatments, and examinations from all Danish hospitals, including inpatient and outpatient specialist care, and provides primary and secondary ICD-10 codes for each contact with a hospital. It was used to identify health care resource use and comorbidities. The Register of Selected Chronic Diseases incorporates data from the National Prescription Register and the Danish National Patient Register and uses algorithms to identify individuals with specific chronic diseases. The Register of Selected Chronic Diseases was used to identify people with asthma and diabetes. Data on sex, date of birth, region of residence, and date of death was drawn from the Danish Civil Registration System to inform sociodemographic characteristics of included individuals and to estimate mortality. The Immigration Register provides information on immigration and emigration and was used to obtain information about individuals emigrating out of Denmark. The Income Register and the Education Register were used to identify individuals’ socioeconomic status and highest attained educational levels, respectively. The Danish Microbiology Database is a nationwide, real-time database of microbiological test results which was used to identify RSV-positive laboratory-confirmed test results.

### 2.4 Exposure assessment

RSV vaccination status was determined using the Vaccination Register. Vaccinated individuals were those who received the adjuvanted RSVPreF3 vaccine during the inclusion period and did not receive any other RSV vaccination by the time of adjuvanted RSVPreF3 vaccination. Vaccinated individuals who received a second vaccination were censored at the date of that second vaccination. Unvaccinated individuals were those who had not received any RSV vaccination by index date. Unvaccinated individuals who subsequently received adjuvanted RSVPreF3 vaccine during the inclusion period were eligible for the vaccinated group.

### 2.5 Outcome definition

Outcomes were identified based on ICD-10 codes and were assessed from 14 days after index date until the earliest of event of interest, end of data availability (May 31, 2026), migration, vaccination with another RSV vaccine, or death. This 14-day period was selected to allow sufficient time for vaccination to induce an immune response.

The primary endpoint was RSV hospitalization, defined as an RSV-coded hospitalization, i.e., an inpatient hospital contact recorded with RSV as a primary or secondary diagnosis code (referred to as the narrower definition). Alternative RSV hospitalization definitions were also used as secondary endpoints. The intermediate definition included an RSV-coded hospitalization, or an ARI-coded hospitalization with an RSV-positive laboratory test, and the broader definition included an RSV-coded hospitalization, or an ARI-coded hospitalization with an RSV-positive laboratory test, or a COPD exacerbation coded hospitalization with an RSV-positive laboratory test.

Other RSV-specific endpoints were also included, such as RSV-LRTD hospitalization, any RSV-coded secondary care contact (including inpatient and outpatient), and health care resource use endpoints associated with an RSV-positive laboratory test. For a full list of outcomes used in this study and their definition, see Supplementary Table S1.

### 2.6 Matching and covariates

Each vaccinated individual was matched (without replacement) 1:4 to unvaccinated individuals selected from the study population who, at the time of matching, had not received any RSV vaccine (risk-set sampling). They were exact matched on age, sex, and number and type of COPD exacerbations in the previous year; and propensity score matching was used for COPD treatment type in the previous year, baseline comorbidities (Charlson comorbidity index, asthma, diabetes, chronic heart failure, chronic kidney disease and immunocompromised status), educational level, region of residence, vaccination history (influenza, COVID-19, and pneumococcal), and occurrence of ≥1 hospitalization during the previous year.

### 2.7 Statistical analysis

Vaccine uptake was estimated overall and stratified by season and calendar month. It was presented in a descriptive manner, with numbers and proportions. For these estimates, the denominator consisted of individuals who met the eligibility criteria at the end of each season and each month, respectively. It was estimated for the totality of the sample population, but also in subgroups defined by age, comorbidities, immunocompromised status, and region of residence.

Regarding baseline sociodemographic and clinical characteristics, counts and proportions were provided for dichotomous and multinomial variables, while means and standard deviations (SDs) were provided for continuous variables. Differences in baseline characteristics between vaccinated and unvaccinated individuals were assessed using χ²-tests and t-tests, as well as standardized mean differences (SMD). An SMD <0.1 was interpreted as indicating a negligible difference between groups.

Hazard ratios of outcomes were assessed using Cox proportional hazards models. Vaccine effectiveness was estimated as (1 – hazard ratio) x 100. When <5 events were observed, Cox proportional hazard models could not be reliably used, and incidence rate ratios were used instead. Vaccine effectiveness was then estimated as (1 – incidence rate ratio) x 100 and exact confidence intervals (CIs) were calculated using the Poisson distribution. Due to data protection rules, it was not possible to report on <5 units; therefore, a range of 1–4 was used to estimate vaccine effectiveness and corresponding 95% CI, which were presented as an interval for potential scenarios where 1 or 4 events occurred. When zero events were observed, a one-sided test was assumed in the calculation of the upper CI limit.

Four different VE estimates were produced for each outcome of interest: overall one-season, one-season 2024/25, one-season 2025/26, and two-season (see Figure 1). For the overall one-season vaccine effectiveness, individuals vaccinated in season 1 (2024/25) were assessed for outcomes during season 1 and individuals vaccinated during season 2 (2025/26) were assessed for outcomes during season 2 and an overall one-season vaccine effectiveness was estimated including the two groups of individuals combined. The one-season vaccine effectiveness was also stratified by season (2024/25 and 2025/26), to assess between-season variation. The two-season vaccine effectiveness was estimated among individuals vaccinated during season 1, with outcomes assessed during the whole study period (August 2024 to May 2026).

**Figure 1.**
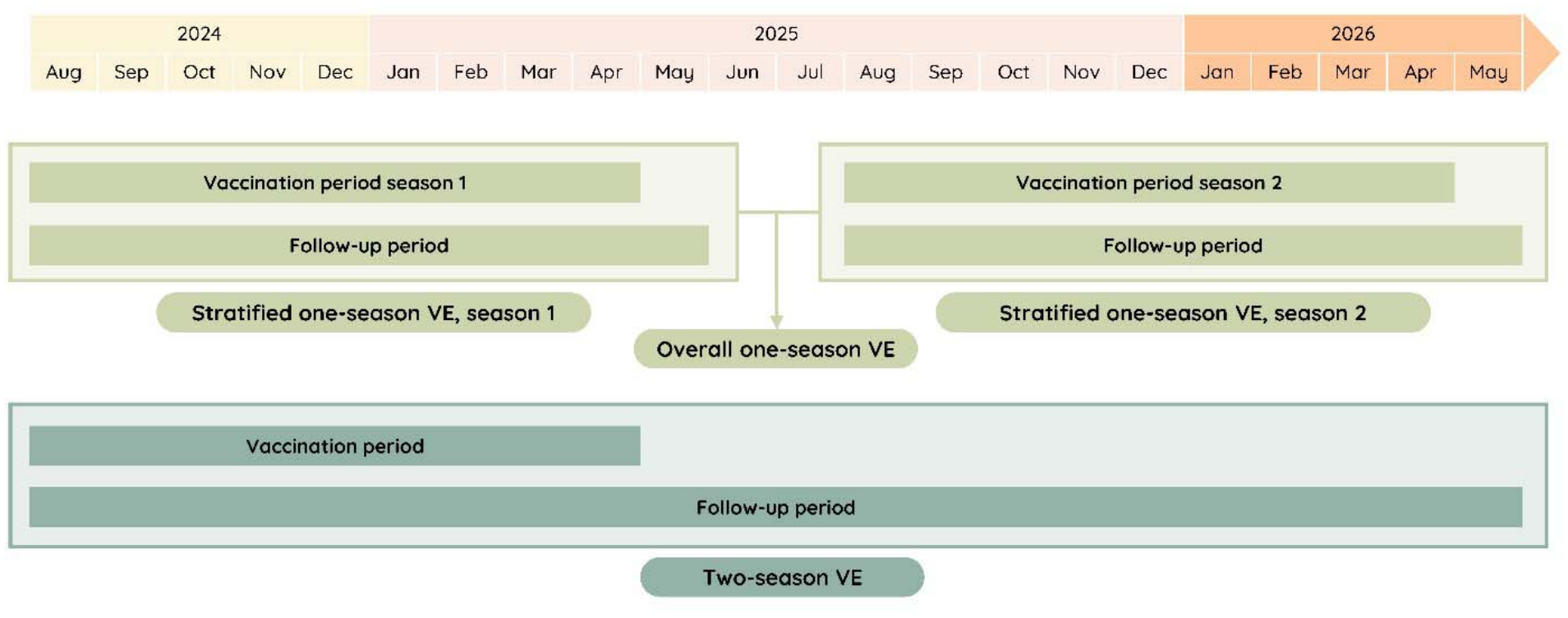
Seasonal analyses conducted and time periods included. VE, vaccine effectiveness [ALT text : A line graph illustrating the timeline of the one-season and two-season analyses, showing the vaccination periods and follow-up periods over the months, from August 2024 to May 2026.]

Three different sensitivity analyses were also conducted. First, individuals vaccinated in the period between May 1, 2025 and July 31, 2025 were included in the season 2 cohort. In the second sensitivity analysis, a continuous approach to vaccine effectiveness estimation was used. Individuals contributed person-time continuously from 14 days post-index, and comparisons were made over fixed time horizons (6, 12, and 18 months), independent of the seasonal RSV cycle. By removing the seasonal restriction, this analysis examined whether the vaccine effectiveness estimates were sensitive to the way follow-up time is structured. Finally, in the third sensitivity analysis, the low-risk period between June 1, 2025 and July 31, 2025 was excluded from the two-season analysis, to enable indirect comparability between the one-season and two-season analyses.

### 2.8 Ethical considerations

This study complied with all applicable laws regarding participant privacy. No direct subject contact or primary collection of individual human subject data occurred. Study results were in tabular form and aggregate analyses that omitted subject identification, therefore informed consent, ethics committee, or Institutional Review Board approval were not sought. This article does not include subject identifiers.

## 3. Results

During the study period, we identified 139,244 eligible individuals, of which 11,552 received the adjuvanted RSVPreF3 vaccine (Figure 2). Among vaccinated individuals, 7,447 had an index date during season 2024/25 and 4,105 during season 2025/26, >99.9% were successfully matched to 4 unvaccinated counterparts. Therefore, the one-season analysis included 11,552 vaccinated and 46,207 matched unvaccinated individuals (median follow-up time: 184 and 172 days, respectively), and the two-season analysis included 7,447 vaccinated and 29,788 matched unvaccinated individuals (median follow-up time: 538 and 495 days, respectively). Supplementary Figure S1 shows the seasonal uptake of adjuvanted RSVPreF3 vaccine and its monthly distribution.

**Figure 2.**
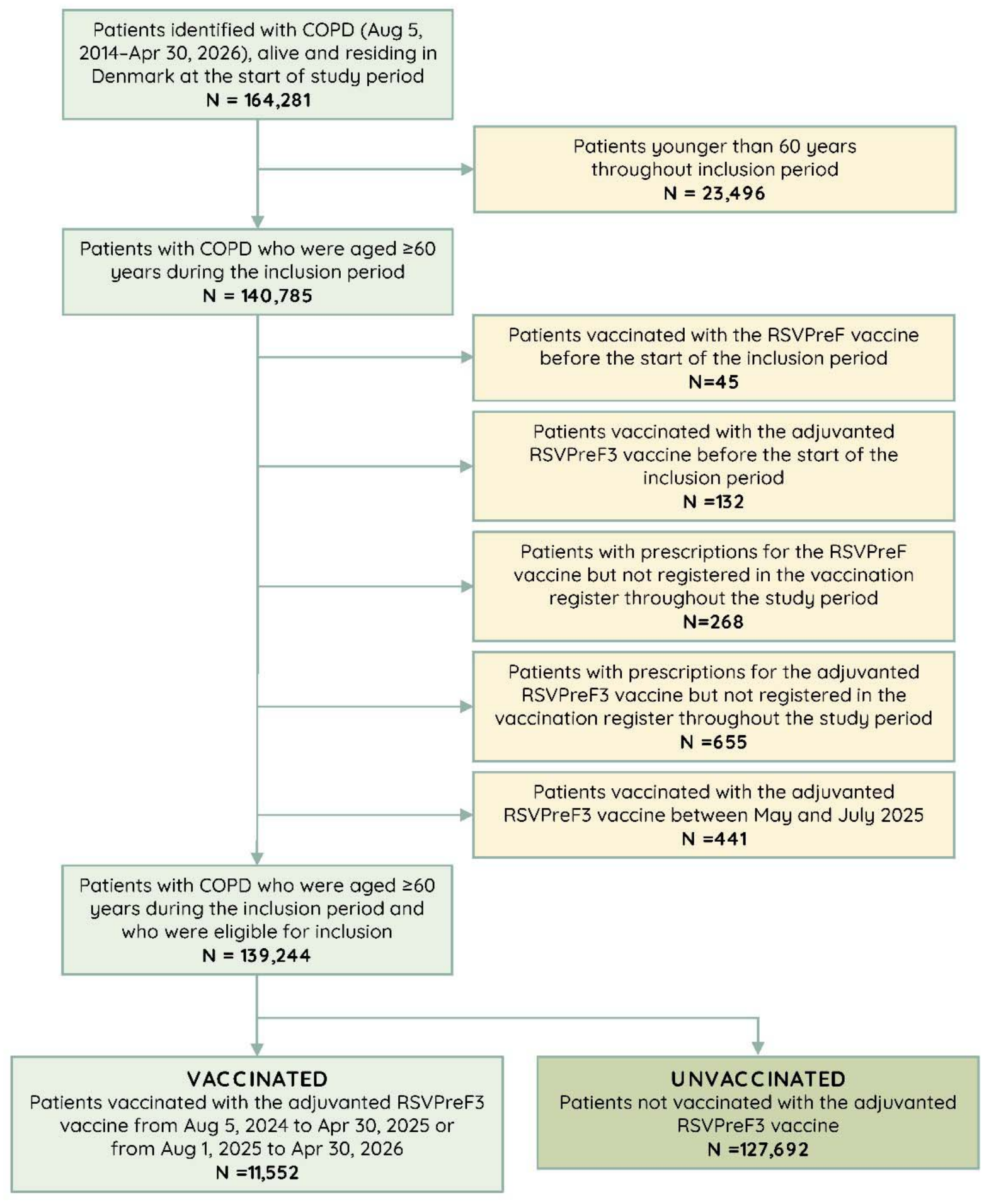
Study flow chart. COPD, chronic obstructive pulmonary disease; N, number of patients; RSV, respiratory syncytial virus [ALT text : A graph with boxes showing the patient attrition in the analysis, starting from 164,281 adults with COPD identified during the study period, and ending with eligible vaccinated and unvaccinated patients with COPD.]

### 3.1 Baseline characteristics

In the total sample, both vaccinated and unvaccinated cohorts included slightly more female individuals (55.2% and 52.2% for the vaccinated and unvaccinated cohorts, respectively) and had comparable mean ages (74.5 years and 74.3 years), although the unvaccinated population included more individuals from age groups 60–64 years (16.9%) and ≥85 years (11.8%) compared with the vaccinated population (10.4% and 7.4%, respectively). The vaccinated population had more COPD exacerbations in the previous year and more comorbidities (Table 1). After matching, the vaccinated and unvaccinated groups were well balanced, with an SMD <0.10 for all baseline sociodemographic and clinical characteristics (Table 2), for both seasons separately and overall.

**Table 1.** Baseline sociodemographic and clinical characteristics of individuals aged ≥60 years with COPD vaccinated with adjuvanted RSVPreF3 and individuals not vaccinated with an RSV vaccine.

|  | **Vaccinated in 2024/25 or 2025/26** | **Unvaccinated** | **SMD** | **p-value** |
|---|---|---|---|---|
| N (%) | 11,552 (100.0%) | 127,692 (100.0%) |  |  |
| **Sex, n (%)** |  |  | 0.06 | <0.001 |
| Male | 5,175 (44.8%) | 61,012 (47.8%) |  |  |
| Female | 6,377 (55.2%) | 66,680 (52.2%) |  |  |
| **Age in years, mean (SD)** | 74.5 (7.2) | 74.3 (8.6) | 0.03 | 0.003 |
| **Distribution of age in years, n (%)** |  |  | 0.11 | <0.001 |
| 60–64 | 1,206 (10.4%) | 21,527 (16.9%) |  |  |
| 65–69 | 2,122 (18.4%) | 21,520 (16.9%) |  |  |
| 70–74 | 2,721 (23.6%) | 24,189 (18.9%) |  |  |
| 75–79 | 2,781 (24.1%) | 26,112 (20.4%) |  |  |
| 80–84 | 1,873 (16.2%) | 19,334 (15.1%) |  |  |
| ≥85 | 849 (7.3%) | 15,010 (11.8%) |  |  |
| **Ethnicity, n (%)** |  |  | 0.13 | <0.001 |
| Danish | 11,236 (97.3%) | 120,396 (94.3%) |  |  |
| Scandinavian (excl. Danish) | 92 (0.8%) | 957 (0.7%) |  |  |
| European (excl. Scandinavian) | 159 (1.4%) | 3,909 (3.1%) |  |  |
| Rest of world or unknown | 65 (0.6%) | 2,430 (1.9%) |  |  |
| **Region of residence in Denmark, n (%)** |  |  | 0.14 | <0.001 |
| North | 2,077 (18.0%) | 14,740 (11.5%) |  |  |
| Central | 3,174 (27.5%) | 27,924 (21.9%) |  |  |
| Southern | 2,782 (24.1%) | 30,795 (24.1%) |  |  |
| Capital | 2,105 (18.2%) | 32,174 (25.2%) |  |  |
| Zealand | 1,414 (12.2%) | 22,059 (17.3%) |  |  |
| **Marital status, n (%)** |  |  | 0.12 | <0.001 |
| Unmarried | 1,041 (9.0%) | 14,508 (11.4%) |  |  |
| Married | 6,103 (52.8%) | 56,611 (44.3%) |  |  |
| Divorced | 2,241 (19.4%) | 28,848 (22.6%) |  |  |
| Widow/Widower | 2,167 (18.8%) | 27,725 (21.7%) |  |  |
| **Highest educational level attained, n (%)** |  |  | 0.07 | <0.001 |
| Primary | 4,100 (35.5%) | 50,749 (39.7%) |  |  |
| Secondary | 5,030 (43.5%) | 53,227 (41.7%) |  |  |
| Short/medium-term higher | 1,864 (16.1%) | 16,990 (13.3%) |  |  |
| Long-term higher | 363 (3.1%) | 3,416 (2.7%) |  |  |
| Unknown | 195 (1.7%) | 3,310 (2.6%) |  |  |
| **Income in the year prior to the start of the inclusion period, n (%)** |  |  | 0.09 | <0.001 |
| <EUR 20,000 | 475 (4.1%) | 7,210 (5.6%) |  |  |
| EUR 20,000–34,999 | 5,284 (45.7%) | 63,545 (49.8%) |  |  |
| EUR 35,000–54,999 | 3,709 (32.1%) | 41,405 (32.4%) |  |  |
| ≥EUR 55,000 | 1,312 (11.4%) | 14,486 (11.3%) |  |  |
| Unknown | 772 (6.7%) | 1,046 (0.8%) |  |  |
| **COPD exacerbation in year prior to inclusion period, n (%)** |  |  | 0.32 | <0.001 |
| No exacerbations | 7,179 (62.1%) | 101,125 (79.2%) |  |  |
| 1 moderate exacerbation | 1,870 (16.2%) | 13,122 (10.3%) |  |  |
| ≥2 moderate exacerbations and/or severe exacerbation | 2,503 (21.7%) | 13,445 (10.5%) |  |  |
| **Hospital and health care contact, n (%)** |  |  |  |  |
| RSV hospital contact in the previous season, n (%) | 64 (0.6%) | 129 (0.1%) | 0.08 | <0.001 |
| ARI hospital contact in the previous season, n (%) | 1,156 (10.0%) | 8,715 (6.8%) | 0.11 | <0.001 |
| A health care contact in the 3 months prior to start of inclusion period, n (%) | 11,290 (97.7%) | 116,741 (91.4%) | 0.28 | <0.001 |
| All-cause hospitalization in year prior to start of inclusion period, n (%) | 3,197 (27.7%) | 33,152 (26.0%) | 0.04 | <0.001 |
| **Vaccination history (non-RSV), n (%)** |  |  |  |  |
| Receipt of influenza vaccine in the previous season, n (%) | 10,291 (89.1%) | 95,349 (74.7%) | 0.38 | <0.001 |
| Receipt of COVID-19 vaccine in the previous season, n (%) | 10,088 (87.3%) | 92,118 (72.1%) | 0.38 | <0.001 |
| Receipt of pneumococcus vaccine within five years of start of inclusion period, n (%) | 8,120 (70.3%) | 93,748 (73.4%) | 0.07 | <0.001 |
| **Presence of comorbidities<sup>a</sup>, n (%)** |  |  |  |  |
| Advanced liver disease | 236 (2.0%) | 3,385 (2.7%) | 0.04 | <0.001 |
| Any chronic respiratory/pulmonary disease (except COPD and asthma) | 844 (7.3%) | 6,938 (5.4%) | 0.08 | <0.001 |
| Asthma | 6,332 (54.8%) | 60,338 (47.3%) | 0.15 | <0.001 |
| Chronic heart failure | 818 (7.1%) | 10,864 (8.5%) | 0.05 | <0.001 |
| Chronic kidney disease | 358 (3.1%) | 5,534 (4.3%) | 0.07 | <0.001 |
| Diabetes | 1,747 (15.1%) | 22,959 (18.0%) | 0.08 | <0.001 |
| HIV/AIDS | 13 (0.1%) | 178 (0.1%) | 0.01 | 0.538 |
| Immunocompromised | 1,455 (12.6%) | 14,594 (11.4%) | 0.04 | <0.001 |
| MACE | 1,034 (9.0%) | 15,119 (11.8%) | 0.09 | <0.001 |
| **Charlson Comorbidity Index (CCI) score, n (%)** |  |  | 0.09 | <0.001 |
| 0 | 2,519 (21.8%) | 32,030 (25.1%) |  |  |
| 1–2 | 7,239 (62.7%) | 72,857 (57.1%) |  |  |
| 3–4 | 1,610 (13.9%) | 19,724 (15.4%) |  |  |
| ≥5 | 184 (1.6%) | 3,081 (2.4%) |  |  |

<sup>a</sup>Comorbidity status was assessed based on diagnoses recorded in the 10 years prior to the start of the inclusion period.
ARI, acute respiratory infection; COPD, chronic obstructive pulmonary disease; COVID-19, coronavirus disease 2019; EUR, euros; excl., excluding; HIV/AIDS, human immunodeficiency virus/acquired immunodeficiency syndrome; MACE, major adverse cardiovascular events; N/ n, number; RSV, respiratory syncytial virus; SMD, standardized mean difference; SD, standard deviation.

**Table 2.** Baseline sociodemographic and clinical characteristics of individuals aged ≥60 years with COPD vaccinated with adjuvanted RSVPreF3 and matched individuals not vaccinated with an RSV vaccine included in the one- and two-season vaccine effectiveness analysis.

|  | Vaccinated in 2024/25<sup>a</sup> | Matched unvaccinated<sup>a</sup> | SMD | Vaccinated in 2025/26<sup>b</sup> | Matched unvaccinated<sup>b</sup> | SMD | Vaccinated in 2024/25 or 2025/26<sup>c</sup> | Matched unvaccinated<sup>c</sup> | SMD |
|---|---|---|---|---|---|---|---|---|---|
| N (%) | 7,447<br>(100.0%) | 29,788<br>(100.0%) |  | 4,105<br>(100.0%) | 16,419<br>(100.0%) |  | 11,552<br>(100.0%) | 46,207<br>(100.0%) |  |
| **Sex, n (%)** |  |  | 0.00 |  |  | 0.00 |  |  | 0.00 |
| Male | 3,357<br>(45.1%) | 13,428<br>(45.1%) |  | 1,818<br>(44.3%) | 7,271<br>(44.3%) |  | 5,175 (44.8%) | 20,699<br>(44.8%) |  |
| Female | 4,090<br>(54.9%) | 16,360<br>(54.9%) |  | 2,287<br>(55.7%) | 9,148<br>(55.7%) |  | 6,377 (55.2%) | 25,508<br>(55.2%) |  |
| **Age in years, mean (SD)** | 74.5<br>(7.1) | 74.5<br>(7.1) | 0.00 | 74.6<br>(7.4) | 74.6<br>(7.4) | 0.00 | 74.5<br>(7.2) | 74.5<br>(7.2) | 0.00 |
| **Distribution of age in years, n (%)** |  |  | 0.00 |  |  | 0.00 |  |  | 0.00 |
| 60–64 | 744<br>(10.0%) | 2,944<br>(9.9%) |  | 462<br>(11.3%) | 1,845<br>(11.2%) |  | 1,206<br>(10.4%) | 4,789<br>(10.4%) |  |
| 65–69 | 1,387<br>(18.6%) | 5,573<br>(18.7%) |  | 735<br>(17.9%) | 2,978<br>(18.1%) |  | 2,122<br>(18.4%) | 8,551<br>(18.5%) |  |
| 70–74 | 1,805<br>(24.2%) | 7,175<br>(24.1%) |  | 916<br>(22.3%) | 3,622<br>(22.1%) |  | 2,721<br>(23.6%) | 10,797<br>(23.4%) |  |
| 75–79 | 1,802<br>(24.2%) | 7,260<br>(24.4%) |  | 979<br>(23.8%) | 3,910<br>(23.8%) |  | 2,781<br>(24.1%) | 11,170<br>(24.2%) |  |
| 80–84 | 1,169<br>(15.7%) | 4,696<br>(15.8%) |  | 704<br>(17.1%) | 2,804<br>(17.1%) |  | 1,873<br>(16.2%) | 7,500<br>(16.2%) |  |
| ≥85 | 540<br>(7.3%) | 2,140<br>(7.2%) |  | 309<br>(7.5%) | 1,260<br>(7.7%) |  | 849<br>(7.3%) | 3,400<br>(7.4%) |  |
| **Ethnicity, n (%)** |  |  | 0.05 |  |  | 0.07 |  |  | 0.06 |
| Danish | 7,243<br>(97.3%) | 28,660<br>(96.2%) |  | 3,993<br>(97.3%) | 15,731<br>(95.8%) |  | 11,236<br>(97.3%) | 44,391<br>(96.1%) |  |
| Scandinavian (excl. Danish) | 70<br>(0.9%) | 250<br>(0.8%) |  | 22<br>(0.5%) | 119<br>(0.7%) |  | 92<br>(0.8%) | 369<br>(0.8%) |  |
| European (excl. Scandinavian) | 91<br>(1.2%) | 577<br>(1.9%) |  | 68<br>(1.7%) | 355<br>(2.2%) |  | 159<br>(1.4%) | 932<br>(2.0%) |  |
| Rest of world or unknown | 43<br>(0.6%) | 301<br>(1.0%) |  | 22<br>(0.5%) | 214<br>(1.3%) |  | 65<br>(0.6%) | 515<br>(1.1%) |  |
| **Region of residence in Denmark, n (%)** |  |  | 0.03 |  |  | 0.05 |  |  | 0.02 |
| North | 1,260<br>(16.9%) | 5,432<br>(18.2%) |  | 817<br>(19.9%) | 2,709<br>(16.5%) |  | 2,077<br>(18.0%) | 8,141<br>(17.6%) |  |
| Central | 2,024<br>(27.2%) | 8,412<br>(28.2%) |  | 1,150<br>(28.0%) | 4,925<br>(30.0%) |  | 3,174<br>(27.5%) | 13,337<br>(28.9%) |  |
| Southern | 1,819<br>(24.4%) | 7,234<br>(24.3%) |  | 963<br>(23.5%) | 3,586<br>(21.8%) |  | 2,782<br>(24.1%) | 10,820<br>(23.4%) |  |
| Capital | 1,427<br>(19.2%) | 5,141<br>(17.3%) |  | 678<br>(16.5%) | 2,976<br>(18.1%) |  | 2,105<br>(18.2%) | 8,117<br>(17.6%) |  |
| Zealand | 917<br>(12.3%) | 3,569<br>(12.0%) |  | 497<br>(12.1%) | 2,223<br>(13.5%) |  | 1,414<br>(12.2%) | 5,792<br>(12.5%) |  |
| **Marital status, n (%)** |  |  | 0.06 |  |  | 0.08 |  |  | 0.07 |
| Unmarried | 665<br>(8.9%) | 2,892<br>(9.7%) |  | 376<br>(9.2%) | 1,781<br>(10.8%) |  | 1,041<br>(9.0%) | 4,673<br>(10.1%) |  |
| Married | 3,965<br>(53.2%) | 14,579<br>(48.9%) |  | 2,138<br>(52.1%) | 7,660<br>(46.7%) |  | 6,103<br>(52.8%) | 22,239<br>(48.1%) |  |
| Divorced | 1,432<br>(19.2%) | 6,246<br>(21.0%) |  | 809<br>(19.7%) | 3,705<br>(22.6%) |  | 2,241<br>(19.4%) | 9,951<br>(21.5%) |  |
| Widow/Widower | 1,385<br>(18.6%) | 6,071<br>(20.4%) |  | 782<br>(19.0%) | 3,273<br>(19.9%) |  | 2,167<br>(18.8%) | 9,344<br>(20.2%) |  |
| **Highest educational level attained, n (%)** |  |  | 0.03 |  |  | 0.02 |  |  | 0.03 |
| Primary | 2,579<br>(34.6%) | 10,666<br>(35.8%) |  | 1,521<br>(37.1%) | 6,201<br>(37.8%) |  | 4,100<br>(35.5%) | 16,867<br>(36.5%) |  |
| Secondary | 3,206<br>(43.1%) | 13,193<br>(44.3%) |  | 1,824<br>(44.4%) | 7,372<br>(44.9%) |  | 5,030<br>(43.5%) | 20,565<br>(44.5%) |  |
| Short/medium-term higher | 1,272<br>(17.1%) | 4,684<br>(15.7%) |  | 592<br>(14.4%) | 2,178<br>(13.3%) |  | 1,864<br>(16.1%) | 6,862<br>(14.9%) |  |
| Long-term higher | 271<br>(3.6%) | 794<br>(2.7%) |  | 92<br>(2.2%) | 275<br>(1.7%) |  | 363<br>(3.1%) | 1,069<br>(2.3%) |  |
| Unknown | 119<br>(1.6%) | 451<br>(1.5%) |  | 76<br>(1.9%) | 393<br>(2.4%) |  | 195<br>(1.7%) | 844<br>(1.8%) |  |
| **Income in the year prior to the start of the inclusion period, n (%)** |  |  | 0.03 |  |  | 0.03 |  |  | 0.03 |
| < EUR 20,000 | 350<br>(4.7%) | 1,536<br>(5.2%) |  | 125<br>(3.1%) | 539<br>(3.3%) |  | 475<br>(4.1%) | 2,075<br>(4.5%) |  |
| EUR 20,000–34,999 | 3,695<br>(49.6%) | 15,279<br>(51.3%) |  | 1,589<br>(38.7%) | 6,665<br>(40.6%) |  | 5,284<br>(45.7%) | 21,944<br>(47.5%) |  |
| EUR 35,000–54,999 | 2,503<br>(33.6%) | 9,938<br>(33.4%) |  | 1,206<br>(29.4%) | 4,673<br>(28.5%) |  | 3,709<br>(32.1%) | 14,611<br>(31.6%) |  |
| ≥EUR 55,000 | 899<br>(12.1%) | 3,035<br>(10.2%) |  | 413<br>(10.1%) | 1,454<br>(8.9%) |  | 1,312<br>(11.4%) | 4,489<br>(9.7%) |  |
| Unknown | - | - |  | 772<br>(18.8%) | 3,088<br>(18.8%) |  | 772<br>(6.7%) | 3,088<br>(6.7%) |  |
| **COPD exacerbation in year prior to inclusion period, n (%)** |  |  | 0.00 |  |  | 0.00 |  |  | 0.00 |
| No exacerbations | 4,585<br>(61.6%) | 18,340<br>(61.6%) |  | 2,594<br>(63.2%) | 10,376<br>(63.2%) |  | 7,179<br>(62.1%) | 28,716<br>(62.1%) |  |
| 1 moderate exacerbation | 1,200<br>(16.1%) | 4,800<br>(16.1%) |  | 670<br>(16.3%) | 2,680<br>(16.3%) |  | 1,870<br>(16.2%) | 7,480<br>(16.2%) |  |
| ≥2 moderate exacerbations and/or severe exacerbation | 1,662<br>(22.3%) | 6,648<br>(22.3%) |  | 841<br>(20.5%) | 3,363<br>(20.5%) |  | 2,503<br>(21.7%) | 10,011<br>(21.7%) |  |
| **Hospital and health care contact, n (%)** |  |  |  |  |  |  |  |  |  |
| RSV hospital contact in the previous season, n (%) | 34<br>(0.5%) | 46<br>(0.2%) | 0.05 | 30<br>(0.7%) | 38<br>(0.2%) | 0.07 | 64<br>(0.6%) | 84<br>(0.2%) | 0.06 |
| ARI hospital contact in the previous season, n (%) | 769<br>(10.3%) | 2,664<br>(8.9%) | 0.05 | 387<br>(9.4%) | 1,544<br>(9.4%) | 0.00 | 1,156<br>(10.0%) | 4,208<br>(9.1%) | 0.03 |
| A health care contact in the 3 months prior to start of inclusion period, n (%) | 7,290<br>(97.9%) | 28,443<br>(95.5%) | 0.13 | 4,000<br>(97.4%) | 15,566<br>(94.8%) | 0.14 | 11,290<br>(97.7%) | 44,009<br>(95.2%) | 0.14 |
| All-cause hospitalization in year prior to start of inclusion period, n (%) | 2,084<br>(28.0%) | 8,242<br>(27.7%) | 0.01 | 1,113<br>(27.1%) | 5,011<br>(30.5%) | 0.08 | 3,197<br>(27.7%) | 13,253<br>(28.7%) | 0.02 |
| **Vaccination history (non-RSV), n (%)** |  |  |  |  |  |  |  |  |  |
| Receipt of influenza vaccine in the previous season, n (%) | 6,810<br>(91.4%) | 27,308<br>(91.7%) | 0.01 | 3,481<br>(84.8%) | 13,555<br>(82.6%) | 0.06 | 10,291<br>(89.1%) | 40,863<br>(88.4%) | 0.02 |
| Receipt of COVID-19 vaccine in the previous season, n (%) | 6,703<br>(90.0%) | 26,737<br>(89.8%) | 0.01 | 3,385<br>(82.5%) | 13,137<br>(80.0%) | 0.06 | 10,088<br>(87.3%) | 39,874<br>(86.3%) | 0.03 |
| Receipt of pneumococcus vaccine within five years of start of inclusion period, n (%) | 6,089<br>(81.8%) | 24,786<br>(83.2%) | 0.04 | 2,031<br>(49.5%) | 8,316<br>(50.6%) | 0.02 | 8,120<br>(70.3%) | 33,102<br>(71.6%) | 0.03 |
| **Presence of comorbidities<sup>d</sup>, n (%)** |  |  |  |  |  |  |  |  |  |
| Advanced liver disease | 157<br>(2.1%) | 708<br>(2.4%) | 0.02 | 79<br>(1.9%) | 415<br>(2.5%) | 0.04 | 236<br>(2.0%) | 1,123<br>(2.4%) | 0.03 |
| Any chronic respiratory/pulmonary disease (except COPD and asthma) | 587<br>(7.9%) | 2,003<br>(6.7%) | 0.04 | 257<br>(6.3%) | 998<br>(6.1%) | 0.01 | 844<br>(7.3%) | 3,001<br>(6.5%) | 0.03 |
| Asthma | 4,242<br>(57.0%) | 16,278<br>(54.6%) | 0.05 | 2,090<br>(50.9%) | 8,004<br>(48.7%) | 0.04 | 6,332<br>(54.8%) | 24,282<br>(52.6%) | 0.05 |
| Chronic heart failure | 522<br>(7.0%) | 1,849<br>(6.2%) | 0.03 | 296<br>(7.2%) | 1,149<br>(7.0%) | 0.01 | 818<br>(7.1%) | 2,998<br>(6.5%) | 0.02 |
| Chronic kidney disease | 213<br>(2.9%) | 824<br>(2.8%) | 0.01 | 145<br>(3.5%) | 729<br>(4.4%) | 0.05 | 358<br>(3.1%) | 1,553<br>(3.4%) | 0.01 |
| Diabetes | 1,131<br>(15.2%) | 4,112<br>(13.8%) | 0.04 | 616<br>(15.0%) | 2,706<br>(16.5%) | 0.04 | 1,747<br>(15.1%) | 6,818<br>(14.8%) | 0.01 |
| HIV/AIDS | 8<br>(0.1%) | 26<br>(0.1%) | 0.01 | 5<br>(0.1%) | 17<br>(0.1%) | 0.01 | 13<br>(0.1%) | 43<br>(0.1%) | 0.01 |
| Immunocompromised | 968<br>(13.0%) | 3,631<br>(12.2%) | 0.02 | 487<br>(11.9%) | 1,865<br>(11.4%) | 0.02 | 1,455<br>(12.6%) | 5,496<br>(11.9%) | 0.02 |
| MACE | 647<br>(8.7%) | 2,799<br>(9.4%) | 0.02 | 387<br>(9.4%) | 1,711<br>(10.4%) | 0.03 | 1,034<br>(9.0%) | 4,510<br>(9.8%) | 0.03 |
| **Charlson Comorbidity Index (CCI) score, n (%)** |  |  | 0.05 |  |  | 0.03 |  |  | 0.03 |
| 0 | 1,524<br>(20.5%) | 7,027<br>(23.6%) |  | 995<br>(24.2%) | 3,968<br>(24.2%) |  | 2,519<br>(21.8%) | 10,995<br>(23.8%) |  |
| 1–2 | 4,768<br>(64.0%) | 18,592<br>(62.4%) |  | 2,471<br>(60.2%) | 9,640<br>(58.7%) |  | 7,239<br>(62.7%) | 28,232<br>(61.1%) |  |
| 3–4 | 1,048<br>(14.1%) | 3,751<br>(12.6%) |  | 562<br>(13.7%) | 2,479<br>(15.1%) |  | 1,610<br>(13.9%) | 6,230<br>(13.5%) |  |
| ≥5 | 107<br>(1.4%) | 418<br>(1.4%) |  | 77<br>(1.9%) | 332<br>(2.0%) |  | 184<br>(1.6%) | 750<br>(1.6%) |  |

<sup>a</sup>Included in the one-season VE analysis for season 1 and in the two-season VE analysis.
<sup>b</sup>Included in the one-season VE for season 2 analysis.
<sup>c</sup>Included in the one-season VE analysis overall.
<sup>d</sup>Comorbidity status was assessed based on diagnoses recorded in the 10 years prior to the start of the inclusion period.
ARI, acute respiratory infection; CCI, Charlson Comorbidity Index; COPD, chronic obstructive pulmonary disease; COVID-19, coronavirus disease 2019; EUR, euros; excl., excluding; HIV/AIDS, human immunodeficiency virus/acquired immunodeficiency syndrome; MACE, major adverse cardiovascular events; N/ n, number of patients; RSV, respiratory syncytial virus; SMD, standardized mean difference; SD, standard deviation; VE, vaccine effectiveness.

### 3.2 Vaccine effectiveness

Across two seasons, vaccine effectiveness against RSV hospitalization was 80.4% (95% CI: 51.5 to 92.1) using the narrower definition, 73.8% (48.1 to 86.8) using the intermediate definition, and 66.6% (41.7 to 80.8) using the broader definition (Table 3). Corresponding overall one-season vaccine effectiveness estimates were 80.4–95.1% (55.2–76.8 to 93.3–99.7), 83.7–95.9% (62.7–80.7 to 94.4–99.8), and 87.1–96.8% (70.6–84.7 to 95.6–99.8), respectively.

**Table 3.**
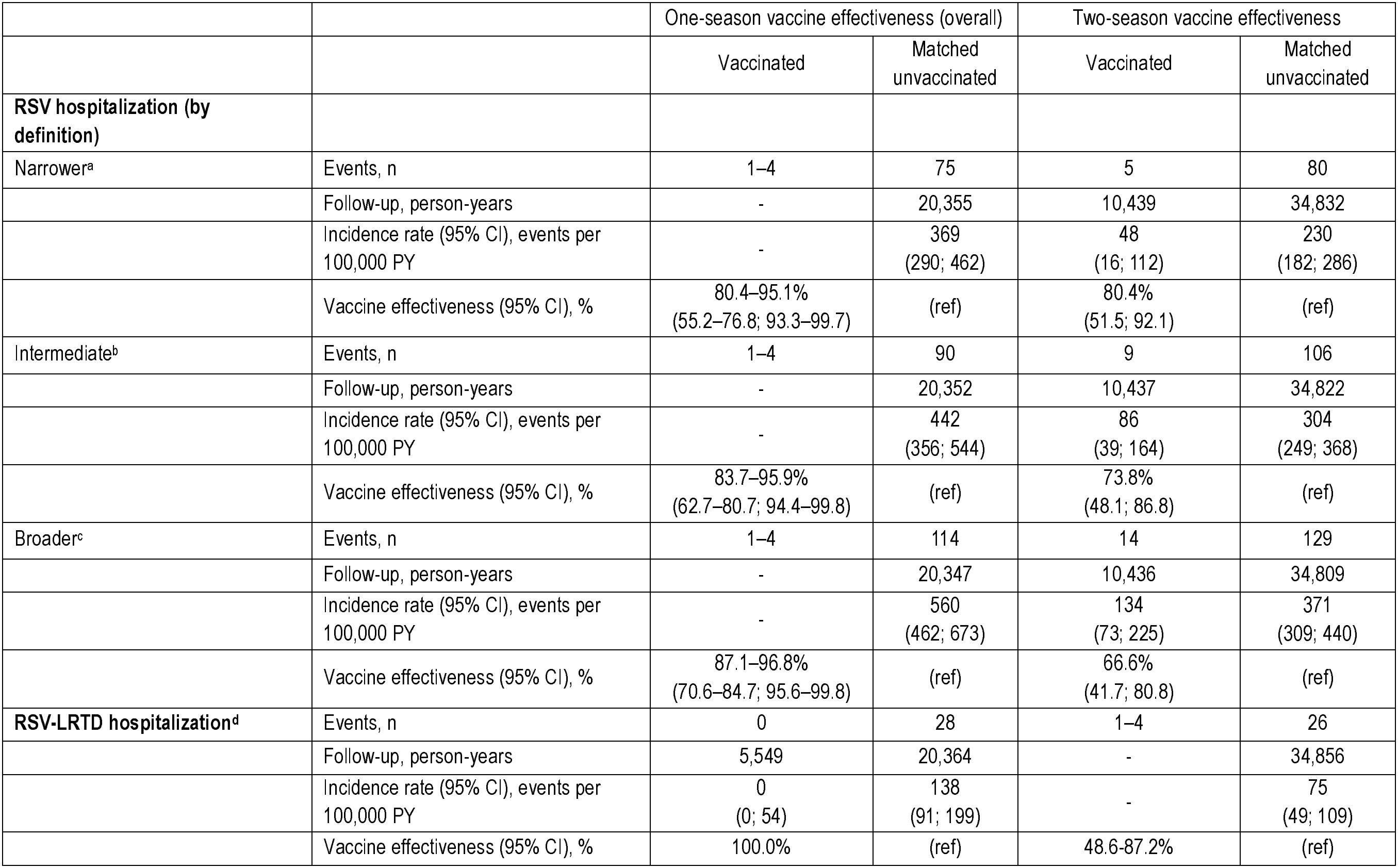
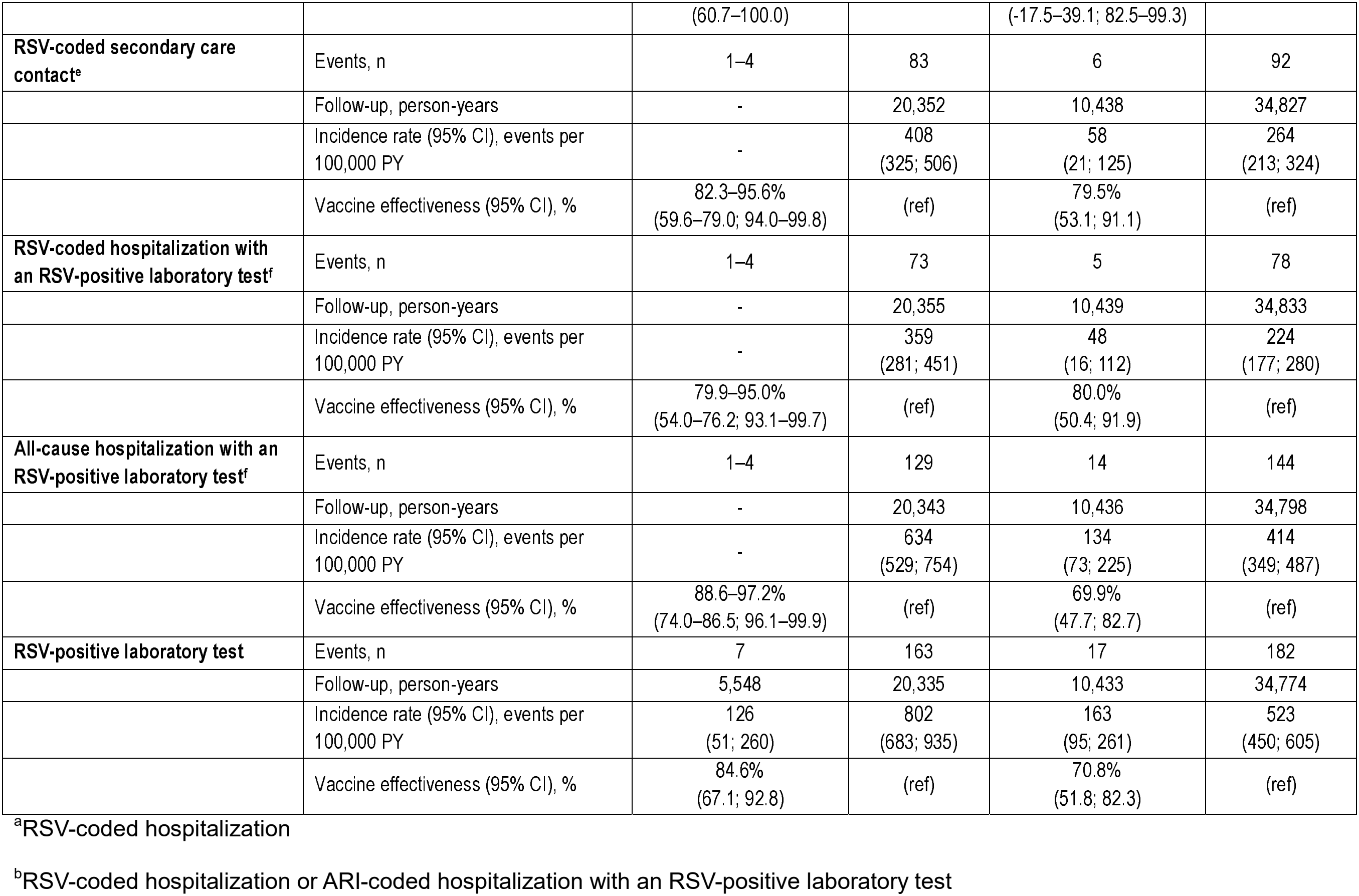
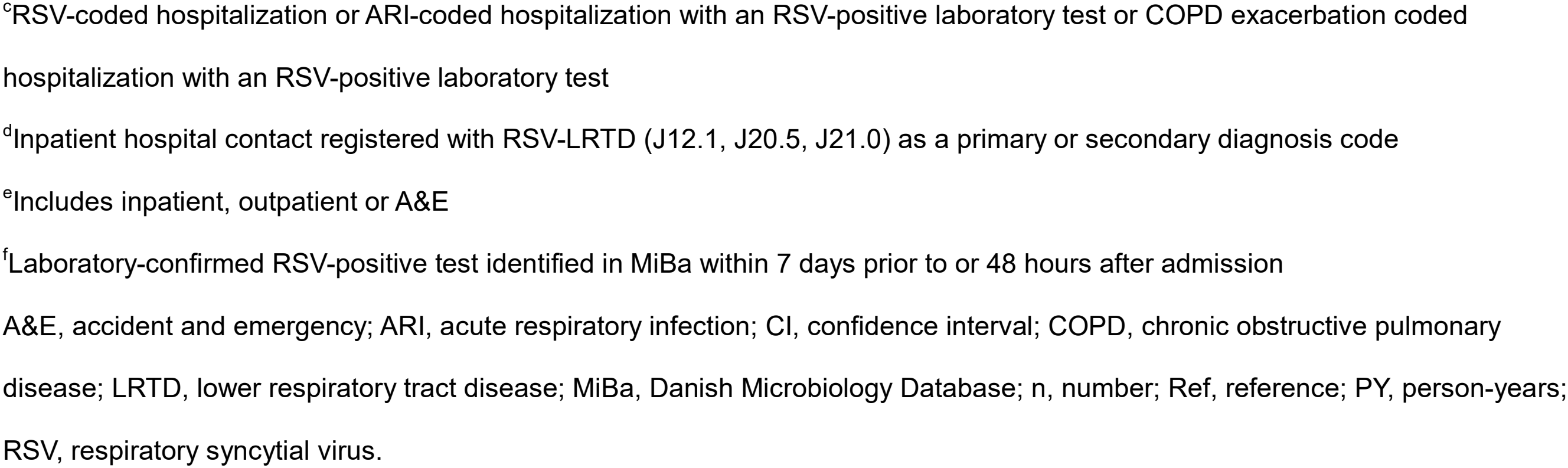
Estimated effectiveness of adjuvanted RSVPreF3 vaccine against RSV hospitalizations and other RSV-specific endpoints among individuals aged ≥60 years living with COPD.

|  |  | One-season vaccine effectiveness (overall) |  | Two-season vaccine effectiveness |  |
|  |  | Vaccinated | Matched unvaccinated | Vaccinated | Matched unvaccinated |
|---|---|---|---|---|---|
| **RSV hospitalization (by definition)** |  |  |  |  |  |
| Narrower<sup>a</sup> | Events, n | 1–4 | 75 | 5 | 80 |
|  | Follow-up, person-years | - | 20,355 | 10,439 | 34,832 |
|  | Incidence rate (95% CI), events per 100,000 PY | - | 369<br>(290; 462) | 48<br>(16; 112) | 230<br>(182; 286) |
|  | Vaccine effectiveness (95% CI), % | 80.4–95.1%<br>(55.2–76.8; 93.3–99.7) | (ref) | 80.4%<br>(51.5; 92.1) | (ref) |
| Intermediate<sup>b</sup> | Events, n | 1–4 | 90 | 9 | 106 |
|  | Follow-up, person-years | - | 20,352 | 10,437 | 34,822 |
|  | Incidence rate (95% CI), events per 100,000 PY | - | 442<br>(356; 544) | 86<br>(39; 164) | 304<br>(249; 368) |
|  | Vaccine effectiveness (95% CI), % | 83.7–95.9%<br>(62.7–80.7; 94.4–99.8) | (ref) | 73.8%<br>(48.1; 86.8) | (ref) |
| Broader<sup>c</sup> | Events, n | 1–4 | 114 | 14 | 129 |
|  | Follow-up, person-years | - | 20,347 | 10,436 | 34,809 |
|  | Incidence rate (95% CI), events per 100,000 PY | - | 560<br>(462; 673) | 134<br>(73; 225) | 371<br>(309; 440) |
|  | Vaccine effectiveness (95% CI), % | 87.1–96.8%<br>(70.6–84.7; 95.6–99.8) | (ref) | 66.6%<br>(41.7; 80.8) | (ref) |
| **RSV-LRTD hospitalization<sup>d</sup>** | Events, n | 0 | 28 | 1–4 | 26 |
|  | Follow-up, person-years | 5,549 | 20,364 | - | 34,856 |
|  | Incidence rate (95% CI), events per 100,000 PY | 0<br>(0; 54) | 138<br>(91; 199) | - | 75<br>(49; 109) |
|  | Vaccine effectiveness (95% CI), % | 100.0% | (ref) | 48.6-87.2% | (ref) |
|  |  | (60.7–100.0) |  | (-17.5–39.1; 82.5–99.3) |  |
| **RSV-coded secondary care contact<sup>e</sup>** | Events, n | 1–4 | 83 | 6 | 92 |
|  | Follow-up, person-years | - | 20,352 | 10,438 | 34,827 |
|  | Incidence rate (95% CI), events per 100,000 PY | - | 408<br>(325; 506) | 58<br>(21; 125) | 264<br>(213; 324) |
|  | Vaccine effectiveness (95% CI), % | 82.3–95.6%<br>(59.6–79.0; 94.0–99.8) | (ref) | 79.5%<br>(53.1; 91.1) | (ref) |
| **RSV-coded hospitalization with an RSV-positive laboratory test<sup>f</sup>** | Events, n | 1–4 | 73 | 5 | 78 |
|  | Follow-up, person-years | - | 20,355 | 10,439 | 34,833 |
|  | Incidence rate (95% CI), events per 100,000 PY | - | 359<br>(281; 451) | 48<br>(16; 112) | 224<br>(177; 280) |
|  | Vaccine effectiveness (95% CI), % | 79.9–95.0%<br>(54.0–76.2; 93.1–99.7) | (ref) | 80.0%<br>(50.4; 91.9) | (ref) |
| **All-cause hospitalization with an RSV-positive laboratory test<sup>f</sup>** | Events, n | 1–4 | 129 | 14 | 144 |
|  | Follow-up, person-years | - | 20,343 | 10,436 | 34,798 |
|  | Incidence rate (95% CI), events per 100,000 PY | - | 634<br>(529; 754) | 134<br>(73; 225) | 414<br>(349; 487) |
|  | Vaccine effectiveness (95% CI), % | 88.6–97.2%<br>(74.0–86.5; 96.1–99.9) | (ref) | 69.9%<br>(47.7; 82.7) | (ref) |
| **RSV-positive laboratory test** | Events, n | 7 | 163 | 17 | 182 |
|  | Follow-up, person-years | 5,548 | 20,335 | 10,433 | 34,774 |
|  | Incidence rate (95% CI), events per 100,000 PY | 126<br>(51; 260) | 802<br>(683; 935) | 163<br>(95; 261) | 523<br>(450; 605) |
|  | Vaccine effectiveness (95% CI), % | 84.6%<br>(67.1; 92.8) | (ref) | 70.8%<br>(51.8; 82.3) | (ref) |

<sup>a</sup>RSV-coded hospitalization
<sup>b</sup>RSV-coded hospitalization or ARI-coded hospitalization with an RSV-positive laboratory test
<sup>c</sup>RSV-coded hospitalization or ARI-coded hospitalization with an RSV-positive laboratory test or COPD exacerbation coded hospitalization with an RSV-positive laboratory test
<sup>d</sup>Inpatient hospital contact registered with RSV-LRTD (J12.1, J20.5, J21.0) as a primary or secondary diagnosis code
<sup>e</sup>Includes inpatient, outpatient or A&E
<sup>f</sup>Laboratory-confirmed RSV-positive test identified in MiBa within 7 days prior to or 48 hours after admission
A&E, accident and emergency; ARI, acute respiratory infection; CI, confidence interval; COPD, chronic obstructive pulmonary disease; LRTD, lower respiratory tract disease; MiBa, Danish Microbiology Database; n, number; Ref, reference; PY, person-years; RSV, respiratory syncytial virus.

Vaccine effectiveness against an RSV-positive laboratory test across two seasons was 70.8% (51.8 to 82.3) and corresponding overall one-season estimate was 84.6% (67.1 to 92.8) (Table 3). Vaccine effectiveness against all-cause hospitalization with an RSV-positive laboratory test across two seasons was 69.9% (47.7 to 82.7) and corresponding overall one-season estimate was 88.6–97.2% (74.0–86.5 to 96.1–99.9).

One-season vaccine effectiveness stratified by season (2024/25 season and 2025/26 season) are presented in Supplementary Table S2.

Across one or two seasons, the incidence of all-cause hospitalizations, sepsis and RSV-related prescribed systemic antibiotics or inhalers were lower in vaccinated than unvaccinated individuals (Table 4). The incidence of other endpoints, including all-cause intensive care unit admissions and mechanical ventilation was comparable across vaccinated and unvaccinated individuals.

**Table 4.** Incidence rate and confidence intervals of relevant outcomes among individuals aged ≥60 years with COPD vaccinated with adjuvanted RSVPreF3 and matched unvaccinated individuals (no RSV vaccine)

|  | One-season (overall) incidence rate |  | Two-seasons incidence rate |  |
|  | Events, n | Incidence rate (95% CI), events per 100,000 PY | Events, n | Incidence rate (95% CI), events per 100,000 PY |
|---|---|---|---|---|
| All-cause hospitalizations |  |  |  |  |
| Vaccinated | 2,024 | 40,380 (38,643; 42,182) | 2,909 | 35,085 (33,823; 36,385) |
| Unvaccinated | 8,509 | 46,705 (45,719; 47,710) | 10,445 | 37,479 (36,765; 38,206) |
| All-cause ICU admissions |  |  |  |  |
| Vaccinated | 144 | 2,608 (2,199; 3,070) | 232 | 2,249 (1,969; 2,559) |
| Unvaccinated | 550 | 2,715 (2,493; 2,952) | 841 | 2,441 (2,279; 2,612) |
| Mechanical ventilation |  |  |  |  |
| Vaccinated | 43 | 776 (562; 1,045) | 83 | 799 (636; 990) |
| Unvaccinated | 186 | 915 (788; 1,056) | 298 | 858 (763; 961) |
| Sepsis |  |  |  |  |
| Vaccinated | 69 | 1,247 (970; 1,578) | 116 | 1,118 (924; 1,341) |
| Unvaccinated | 344 | 1,694 (1,520; 1,883) | 535 | 1,545 (1,417; 1,682) |
| ARI hospitalization |  |  |  |  |
| Vaccinated | 518 | 9,558 (8,753; 10,419) | 852 | 8,622 (8,053; 9,222) |
| Unvaccinated | 2,118 | 10,660 (10,212; 11,125) | 2,850 | 8,581 (8,269; 8,902) |
| RSV-related prescribed systemic antibiotics<sup>a</sup> |  |  |  |  |
| Vaccinated | 5 | 90 (29; 210) | 11 | 105 (53; 189) |
| Unvaccinated | 65 | 319 (247; 407) | 81 | 233 (185; 289) |
| RSV-related prescribed inhalers |  |  |  |  |
| Vaccinated | 6 | 108 (40; 235) | 10 | 96 (46; 176) |
| Unvaccinated | 104 | 511 (418; 619) | 103 | 296 (242; 359) |
| RSV-related prescribed systemic steroids |  |  |  |  |
| Vaccinated | 1–4 | - | 1–4 | - |
| Unvaccinated | 40 | 196 (140; 268) | 43 | 123 (89; 166) |

<sup>a</sup>Antibiotic prescription was considered RSV-related if it was preceded or closely followed by an RSV-coded hospitalization or by a laboratory-confirmed RSV-positive test (within 28 days before to 48 hours after prescription).
ARI, acute respiratory infection; CI, confidence interval; COPD, chronic obstructive pulmonary disease; ICU, intensive care unit; n, number; PY, person-years; RSV, respiratory syncytial virus.

### 3.3 Sensitivity analysis

Sensitivity analyses were conducted for the vaccine effectiveness using the narrower definition of RSV hospitalization. In the sensitivity analysis where individuals vaccinated in the period between May 1, 2025 and July 31, 2025 were included, the results were comparable. The one-season vaccine effectiveness overall was 78.2–94.6% (95% CI: 50.2–74.2 to 92.6–99.7).

The sensitivity analysis where a continuous approach to vaccine effectiveness estimation was used yielded similar results, with estimates of 78.8–94.7% (95% CI: 51.4–74.8 to 92.7–99.7) at 6 months, of 82.2–95.5% (95% CI: 59.2–78.8 to 93.9–99.8) at 12 months, and of 82.5% (95% CI: 60.2 to 92.3) at 18 months.

In the sensitivity analysis where the period between June 1, 2025 and July 31, 2025 was excluded from the two-season analysis, vaccine effectiveness did not change as no event occurred during that period (80.4%, 95% CI: 51.5 to 92.1).

## 4. Discussion

This nationwide cohort study evaluated the real-world effectiveness of adjuvanted RSVPreF3 vaccination among adults aged ≥60 years with COPD in Denmark during the first two RSV seasons following implementation of conditional reimbursement. We found that vaccination was associated with a substantial reduction in RSV-related hospitalizations and other RSV-specific outcomes over both one- and two-season follow-up periods. To our knowledge, this is the first study evaluating vaccine effectiveness of adjuvanted RSVPreF3 vaccination across two RSV seasons in adults with COPD. These results provide important evidence on RSV prevention in routine clinical practice in a patient population at high risk of severe RSV disease.

### 4.1 Vaccine uptake

Vaccine uptake observed in this study over both seasons was low, around 6% during season 2024/25 and below 4% during season 2025/26, consistent with the early adoption phase of a new adult vaccine. A plausible explanation for this limited uptake could be the low awareness of RSV disease severity among older adults, although adults with underlying respiratory conditions had a higher awareness of the disease compared with other risk-groups in a survey conducted in the US [4]. Other possible barriers to vaccine uptake may include lack of referral from health care providers, evolving recommendations, and logistical constraints [22]. Similar challenges have been observed following introduction of other adult respiratory vaccination programs [22].

Vaccination rates in the youngest and oldest age groups tended to be lower. Lower RSV vaccination rates have been observed in the oldest individuals in a previous retrospective cohort study conducted across the US population [23]. Vaccination uptake observed in this analysis was slightly higher in immunocompromised individuals and in individuals with one or more comorbidities besides COPD. This is aligned with a recent systematic review of vaccine uptake in real-world studies, where having one or two comorbidities was associated with a higher vaccine uptake compared with no comorbidities [24] and could reflect a tendency to prioritize vaccination among comorbid individuals.

### 4.2 Vaccine effectiveness

We previously reported first-season effectiveness of adjuvanted RSVPreF3 vaccine among Danish adults with COPD, observing complete protection against RSV-coded hospitalization during the initial season following vaccine introduction [21]. The present analysis expands upon those findings by incorporating an additional RSV season, evaluating a broader range of outcomes, and providing evidence regarding the persistence of protection across two consecutive seasons.

The main finding of this study was the substantial effectiveness of the adjuvanted RSVPreF3 vaccine against RSV-coded hospitalization among older adults living with COPD in routine clinical practice, being 80.4% across two seasons and between 80.4% and 95.1% across one season. Protection was consistently high across the narrower, intermediate and broader RSV hospitalization definitions, and sensitivity analyses, which is particularly reassuring given the recognized underdiagnosis and miscoding of RSV in routine clinical practice [25,26]. A lower effectiveness for broader endpoints definitions was expected because outcome specificity decreases as definitions broaden.

This study also included other RSV-specific outcomes, encompassing RSV-positive laboratory tests and all-cause hospitalization with an RSV-positive laboratory test. The high protection against laboratory-confirmed RSV infection observed in this study (70.8% across two seasons) suggests that the observed reductions in RSV hospitalization are unlikely to be explained by coding practices. Nevertheless, outcomes requiring laboratory confirmation, despite providing greater diagnostic specificity, are more susceptible to variability in testing practices.

Across both one or two seasons, reductions in all-cause hospitalization and sepsis were observed. Although these outcomes are not RSV-specific, reductions may suggest broader clinical benefits associated with prevention of RSV-related complications.

Because these outcomes may be influenced by factors unrelated to RSV infection, causal interpretation should be made cautiously. The effectiveness estimates observed in the present study are broadly consistent with findings from emerging real-world studies in the US, which have shown substantial protection of the adjuvanted RSVPreF3 vaccine against RSV-associated hospitalization among older adults [27–29]. In US adults aged ≥60 years with COPD, the real-world effectiveness of the adjuvanted RSVPreF3 vaccine against RSV-related hospitalization was 71.4% (95% CI: 61.9 to 78.6) across one season, and 62.2% (95% CI: 57.7 to 66.2) across two seasons, based on a restrospective cohort study (CLEAR-VE) using administrative claims data from the Optum research database [29,30]. A test-negative study (VISION) estimated an 83% (95% CI: 73 to 89) vaccine effectiveness against RSV-related hospitalizations for the adjuvanted RSVPreF3 vaccine in immunocompetent adults aged ≥60 years across one season [27]. In a recent study using Veterans Health Administration electronic health records (EHR), adjuvanted RSVPreF3 vaccine effectiveness was 80.3% (65.8 to 90.1) against RSV-associated hospitalization across one season in adults aged ≥60 years [31]. Among patients aged ≥60 years during the 2023/24 RSV season, overall adjuvanted RSVPreF3 vaccine effectiveness against medically-attended ARI was 75.1% (95% CI: 73.6 to 76.4) and 75.5% (95% CI: 73.1 to 77.6) against all-cause hospitalization, using aggregated EHR data from Cosmos [32]. Similarly, we have observed that the vaccinated cohort had fewer all-cause hospitalizations and RSV-coded secondary care contacts compared with matched unvaccinated individuals.

Emerging real-world evidence from the US similarly suggests maintained protection against RSV-associated hospitalization beyond the initial vaccination season in adults aged ≥60 years [28,30]. In a test-negative case-control study (IVY), the adjuvanted RSVPreF3 vaccine demonstrated a 51% vaccine effectiveness (95% CI: 22 to 69) against RSV-associated hospitalization in US adults aged ≥60 years vaccinated against RSV during the previous season, and 64% (47 to 76) across two seasons [28]. In a restrospective cohort study using Optum research database administrative claims (CLEAR-VE), vaccine effectiveness was 62.2% (95% CI: 57.7 to 66.2) across two seasons in US adults ≥60 years [30]. Our findings extend this evidence by demonstrating durability of protection within a nationwide European health care setting and among individuals with COPD, a population frequently underrepresented in real-world effectiveness studies.

Clinical trials demonstrated high efficacy of the adjuvanted RSVPreF3 vaccine against RSV-LRTD and severe RSV-LRTD among older adults [19,20], including those with underlying medical conditions increasing the severity of RSV outcomes [18,20], such as COPD. In clinical trials, a sustained protection against RSV-LRTD has been observed across three RSV seasons [19,20], including in older adults with COPD. RSV-LRTD was used as the main endpoint in clinical trials [20] while the design of the current study allowed RSV hospitalizations to be captured more accurately than RSV-LRTD. The observed protection across two seasons observed in our study is consistent with accumulating evidence from the AReSVi-006 clinical development program, which demonstrated sustained efficacy during the second and third RSV seasons after vaccination [19,20]. In this study, effectiveness against RSV-coded hospitalization across one season ranged between 80.4% and 95.1% and was 80.4% across two seasons. A lower efficacy was also observed in seasons 2 and 3 after vaccination in previous clinical studies [19]. While waning of efficacy over time is expected, disparities across seasons could also stem from difference in virus circulation timing [19]. Long-term protection is particularly relevant for RSV vaccination programs because policy decisions regarding revaccination schedules depend on understanding the duration of protection after a single vaccine dose [33]. Patients with COPD experience a disproportionately high burden of RSV-related morbidity and health care utilization [6].

Prevention of RSV-associated hospitalization in patients with COPD could translate into meaningful reductions in health care resource use and improve patient outcomes.

These findings therefore have implications for vaccination policy, particularly in countries implementing targeted RSV immunization programs for adults at increased risk.

### 4.3 Strengths and limitations

This nationwide cohort study utilized comprehensive Danish health data with near-complete population coverage of adults aged ≥60 years with COPD. Individual-level linkage across high-quality national registers enabled ascertainment of vaccination status, outcomes, and covariates, while maximizing follow-up time. The nationwide design also strengthens the generalizability of findings to similar settings. Other strengths include the evaluation of vaccine effectiveness across two RSV seasons, the assessment of several clinically relevant RSV-specific outcomes, and the inclusion of laboratory data.

Despite these assets, this study had some potential limitations. Some outcomes, for example sepsis, are difficult to capture through registers. Therefore, outcomes reported in this analysis reflect coding and testing practices. Identification of RSV infections relied on ICD-10 diagnosis codes recorded in hospital as well as laboratory data. ICD-10 codes may be subject to misclassification due to variable testing practices, underdiagnosis, and miscoding. In addition, RSV testing is not conducted systematically among all patients presenting with respiratory illness, potentially resulting in under-ascertainment of RSV-specific outcomes [26]. This potential misclassification could lead to underestimation or overestimation of vaccine effectiveness. To mitigate this limitation, we assessed multiple RSV-specific outcome definitions and included laboratory-confirmed RSV endpoints, which helped evaluate the robustness of findings despite potential variability in coding and testing practices.

Confounding by indication may have occurred as individuals at higher risk of severe respiratory illness are usually more likely to be offered or to accept vaccination. Health-seeking behavior bias could also have influenced results, as vaccinated individuals may have greater health care engagement and higher likelihood of RSV testing and diagnosis. These biases could potentially lead to an underestimation of the vaccine effectiveness [34,35]. To account for these potential biases, vaccinated and unvaccinated individuals were matched and were well balanced on relevant socioeconomic and clinical baseline characteristics. However, as with all observational studies, the potential for residual confounding cannot be fully ruled out. Residual confounding from smoking history, COPD severity measures (e.g., FEV1), and functional status could not be fully accounted for in the present study design.

## 5. Conclusions

Adjuvanted RSVPreF3 vaccine demonstrated substantial real-world effectiveness against RSV hospitalization, and other RSV-specific outcomes such as laboratory-confirmed RSV infections, and all-cause hospitalizations with an RSV-positive laboratory test in adults aged ≥60 years with COPD. Evidence of protection across two RSV seasons extends previous observations and supports the use of adjuvanted RSVPreF3 vaccination among adults at increased risk of severe disease. These findings support risk-based RSV vaccination strategies targeting patients with COPD, who experience substantially greater RSV-associated morbidity than the general older-adult population.

## Disclosures

### Ethics declaration

This study was based on pseudonymized individual-level data from Danish national health registers, accessed through Statistics Denmark and the Danish Health Data Authority. In accordance with Section 14(2) of the Danish Act on Research Ethics Review of Health Research Projects, register-based studies using existing health register data without human biological material generally do not require approval from a research ethics committee. Consequently, ethics committee approval was not required for this study. No direct contact with study participants occurred, and all results were reported in aggregated form without subject identifiers.

## Trademark

AREXVY is a trademark owned by or licensed to the GSK group of companies. ABRYSVO is a trademark of Pfizer. mRESVIA is a trademark of Moderna.

## Funding

GSK funded this study (GSK study identifier: 305589) and was involved in all stages of study conduct, including analysis of the data. GSK also took charge of all costs associated with the development and publication of this manuscript.

## Author contributions

**Conceptualization, methodology and writing (review & editing): all authors**

**Data curation, formal analysis and software:** Maria Spanggaard and Kasper Lundgren

**Project administration and visualization:** Maria João Fonseca, Maria Spanggaard and Kasper Lundgren

**Supervision:** Maria João Fonseca and Katherine Theiss-Nyland

**Validation:** Maria João Fonseca, Stanislava Bratković, Yunus Çolak,Marie Helleberg, Jørgen Vestbo, Sara Burns and Katherine Theiss-Nyland

**Writing of original draft:** Maria João Fonseca

## Declaration of interest

**MJ Fonseca, S Bratkovi**ć**, S Burns, K Theiss-Nyland** and **F Gkalapi** are employed and hold financial equities in GSK. **F Gkalapi** also is a member of Athens Medical Association. **Y Çolak** declares payment to his institution from Sanofi; consulting fees from GSK and Roche; payments for presentation by Chiesi, GSK, and Sanofi; travel expenses to attend the European Respiratory Society International Congress 2023, paid by Sanofi; payment from GSK for participating on advisory boards. **M Helleberg** declares payment for work related to the present manuscript by GSK, payment of a study grant to her institution by AstraZeneca, personal payment for presentation from GSK, Abbvie, and Bavarian Nordic; support for attending meetings from Advance Pharma, CSL Behring, and Gilead, and participation to advisory board for MSD, GSK, AstraZeneca, and Bavarian Nordic. **J Vestbo** received personal fees from GSK for work related to the present manuscript, travel expenses to attend the European Respiratory Society International Congress 2026, paid by GSK, and payment for presentations from GSK and AstraZeneca. **M Spanggaard** and **K Løwe Lundgren** work for EY Parthenon, a paid vendor of GSK that has received consulting fees from GSK. The authors declare no other financial or non-financial relationships and activities.

## Declaration of generative AI use

Based on the brief and direction provided by the authors, [GPT 5.2*], a large language model, was used to develop an initial draft of the plain language summary and manuscript abstract. All content was reviewed, edited and approved by the authors, who take full responsibility for the final publication.

## Data Availability

For requests for access to anonymized subject level data, please contact the corresponding author.

## Acknowledgments

The authors thank Enovalife Medical Communication Service Center for editorial assistance, publication coordination, and writing support (Isaac Radziejwoski), on behalf of GSK. The authors also thank Elisa Turriani, and Rachel Reeves for the initial insights on the study concept.

## Data availability statement

For requests for access to anonymized subject level data, please contact the corresponding author.

## Notes

### Competing Interest Statement

MJ Fonseca, S Bratkovic, S Burns, K Theiss-Nyland and F Gkalapi are employed and hold financial equities in GSK. F Gkalapi also is a member of Athens Medical Association. Y Colak declares payment to his institution from Sanofi; consulting fees from GSK and Roche; payments for presentation by Chiesi, GSK, and Sanofi; travel expenses to attend the European Respiratory Society International Congress 2023, paid by Sanofi; payment from GSK for participating on advisory boards. M Helleberg declares payment for work related to the present manuscript by GSK, payment of a study grant to her institution by AstraZeneca, personal payment for presentation from GSK, Abbvie, and Bavarian Nordic; support for attending meetings from Advance Pharma, CSL Behring, and Gilead, and participation to advisory board for MSD, GSK, AstraZeneca, and Bavarian Nordic. J Vestbo received personal fees from GSK for work related to the present manuscript, travel expenses to attend the European Respiratory Society International Congress 2026, paid by GSK, and payment for presentations from GSK and AstraZeneca. M Spanggaard and K Lowe Lundgren work for EY Parthenon, a paid vendor of GSK that has received consulting fees from GSK. The authors declare no other financial or non-financial relationships and activities.

### Author Declarations

This study was based on pseudonymised individual-level data from Danish national health registers, accessed through Statistics Denmark and the Danish Health Data Authority. In accordance with Section 14(2) of the Danish Act on Research Ethics Review of Health Research Projects, register-based studies using existing health register data without human biological material generally do not require approval from a research ethics committee. Consequently, ethics committee approval was not required for this study. No direct contact with study participants occurred, and all results were reported in aggregated form without subject identifiers.

