## Supplemental file for "Effectiveness of adjuvanted RSVPreF3 vaccine against RSV hospitalizations across two seasons among older adults with COPD"

***Supplementary material***

### **Supplementary Table S1**. Definition of included endpoints.

| **Variable** | **Definition and time frame** | **Identification codes used** |
| --- | --- | --- |
| RSV hospitalization defined as RSV-coded hospitalization (narrower definition) | Time to first inpatient hospital contact (date of admission) registered with RSV as a primary or secondary diagnosis code (see RSV ICD-10 codes on the right). Assessed from index date + 14 days until end of follow-up. | Inpatient hospital contact registered with RSV (B97.4, J12.1, J20.5, J21.0) as a primary or secondary diagnosis code. |
| RSV hospitalization defined as RSV-coded hospitalization and/or ARI-coded hospitalization with laboratory-confirmed RSV infection (intermediate definition) | Time to first inpatient hospital contact (date of admission) registered with RSV as a primary or secondary diagnosis code or time to first inpatient hospital contact registered with ARI as a primary or secondary diagnosis code and a laboratory-confirmed RSV-positive test identified in MiBa within 7 days prior to or 48 hours after admission. Assessed from index date + 14 days until end of follow-up. | Inpatient hospital contact registered with RSV (B97.4, J12.1, J20.5, J21.0) as a primary or secondary diagnosis code) or inpatient hospital contact registered with ARI (A37.0, A37.1, A37.8, A37.9, B96.0, B97.2, B97.4, J00 and sublevel J00.9, J01 and sublevels .0, .1, .2, .3, .4, .8, and .9, J02.0, J02.8, J02.9, J03 and sublevels .0, .8, .9, and .9A–9F, J04.0, J04.2, J05.0, J05.1, J06.0, J06.9, J09 and sublevels 1, .1A, and .1B, J10.0, J10.1, J10.2, J11.1, J11.2, J11.8, J12.0, J12.1, J12.2, J12.3, J12.8, J12.9, J13 and sublevels .9, .9A, and .9B, J14 and sublevels .9, .9A, and .9B, J15 and sublevels .0, .1, .2, .3, .4, .5, .6, .7, .8, and .9, J16.0, J16.8, J17 and sublevels .0, .1, .2, .3, and .8, J18.0, J18.1, J18.2, J18.8, J18.9, J20.0, J20.1, J20.2, J20.3, J20.4, J20.5, J20.6, J20.7, J20.8, J20.9, J21.0, J21.1, J21.8, J21.9, J22 and sublevel J22.9, J40 and sublevel J40.9, U07.1, U07.2) as a primary or secondary diagnosis code and a laboratory-confirmed RSV-positive test identified in MiBa within 7 days prior to or 48 hours after admission. |
| RSV hospitalization defined as RSV-coded hospitalization and/or ARI-coded hospitalization with laboratory-confirmed RSV infection and/or COPD exacerbation coded hospitalization with laboratory-confirmed RSV infection (broader definition) | Time to first inpatient hospital contact (date of admission) registered with RSV as a primary or secondary diagnosis code or time to first inpatient hospital contact registered with ARI as a primary or secondary diagnosis code and a laboratory-confirmed RSV-positive test identified in MiBa within 7 days prior to or 48 hours after admission or COPD exacerbation coded hospitalization with laboratory-confirmed RSV-positive test identified in MiBa within 7 days prior to or 48 hours after admission. Assessed from index date + 14 days until end of follow-up. | Inpatient hospital contact registered with RSV (B97.4, J12.1, J20.5, J21.0) as a primary or secondary diagnosis code) or inpatient hospital contact registered with ARI (A37.0, A37.1, A37.8, A37.9, B96.0, B97.2, B97.4, J00 and sublevel J00.9, J01 and sublevels .0, .1, .2, .3, .4, .8, and .9, J02.0, J02.8, J02.9, J03 and sublevels .0, .8, .9, and .9A–9F, J04.0, J04.2, J05.0, J05.1, J06.0, J06.9, J09 and sublevels 1, .1A, and .1B, J10.0, J10.1, J10.2, J11.1, J11.2, J11.8, J12.0, J12.1, J12.2, J12.3, J12.8, J12.9, J13 and sublevels .9, .9A, and. 9B, J14 and sublevels .9, .9A, and .9B, J15 and sublevels .0, .1, .2, .3, .4, .5, .6, .7, .8, and .9, J16.0, J16.8, J17 and sublevels .0, .1, .2, .3, and .8, J18.0, J18.1, J18.2, J18.8, J18.9, J20.0, J20.1, J20.2, J20.3, J20.4, J20.5, J20.6, J20.7, J20.8, J20.9, J21.0, J21.1, J21.8, J21.9, J22 and sublevel J22.9, J40 and sublevel J40.9, U07.1, U07.2) as a primary or secondary diagnosis code and a laboratory-confirmed RSV-positive test identified in MiBa within 7 days prior to or 48 hours after admission or a COPD exacerbation coded hospitalization and a laboratory-confirmed RSV-positive test identified in MiBa within 7 days prior to or 48 hours after admission. |
| RSV-LRTD hospitalization | Time to first inpatient hospital contact (date of admission) registered with an ICD-10 code indicating RSV-LRTD as a primary or secondary diagnosis code. Assessed from index date + 14 days until end of follow-up. | Inpatient hospital contact registered with RSV-LRTD (J12.1, J20.5, J21.0) as a primary or secondary diagnosis code. |
| RSV-coded secondary care contact | Time to first inpatient (date of admission), outpatient or A&E hospital contact registered with RSV as a primary or secondary diagnosis code. Assessed from index date + 14 days until end of follow-up. | Inpatient, outpatient or A&E hospital contact registered with RSV (B97.4, J12.1, J20.5, J21.0) as a primary or secondary diagnosis code. |
| RSV-coded hospitalization with an RSV-positive laboratory test | Time to first inpatient hospital contact (date of admission) registered with RSV as a primary or secondary diagnosis code with a laboratory-confirmed RSV-positive test identified in MiBa within 7 days prior to or 48 hours after admission. Assessed from index date + 14 days until end of follow-up. | Inpatient hospital contact registered with RSV (B97.4, J12.1, J20.5, J21.0) as a primary or secondary diagnosis code with a laboratory-confirmed RSV-positive test identified in MiBa within 7 days prior to or 48 hours after admission. |
| All-cause hospitalization with an RSV-positive laboratory test | Time to first all-cause inpatient hospital contact (date of admission) with a laboratory-confirmed RSV-positive test identified in MiBa within 7 days prior to or 7 days after admission date. Assessed from index date + 14 days until end of follow-up. | All-cause inpatient hospital contact and a laboratory-confirmed RSV-positive test identified in MiBa within 7 days prior to or 48 hours after admission. |
| RSV-positive laboratory test | Time to first laboratory-confirmed RSV-positive test identified in MiBa. Assessed from index date + 14 days until end of follow-up. | Any RSV-positive laboratory test recorded in MiBa. |
| All-cause hospitalizations | Time to first all-cause inpatient hospital contact (date of admission). Assessed from index date + 14 days until end of follow-up. | All-cause inpatient hospital contact. |
| All-cause ICU admissions | Time to first inpatient contact (date of admission). Assessed from index date + 14 days until end of follow-up. | Inpatient hospital contact registered with at least one of the procedure codes: NABB, NABE. |
| Mechanical ventilation | Time to first inpatient or outpatient contact with mechanical ventilation. Assessed from index date + 14 days until end of follow-up. | Inpatient or outpatient contact with a procedure code for treatment with mechanical ventilation (BGDA0; BGAG3) |
| Sepsis | Time to first inpatient or outpatient hospital contact (date of admission) with sepsis. Assessed from index date + 14 days until end of follow-up. | Inpatient or outpatient hospital contact where at least one of the following ICD-10 codes (including sublevels) have been registered as the primary or secondary diagnosis: A40, A41. |
| ARI hospitalization | Time to first inpatient hospital contact (date of admission) registered with ARI as a primary or secondary diagnosis code. Assessed from index date + 14 days until end of follow-up. | Inpatient hospital contact registered with ARI (A37.0, A37.1, A37.8, A37.9, B96.0, B97.2, B97.4, J00 and sublevel J00.9, J01 and sublevels .0, .1, .2, .3, .4, .8, and .9, J02.0, J02.8, J02.9, J03 and sublevels .0, .8, .9, and .9A–9F, J04.0, J04.2, J05.0, J05.1, J06.0, J06.9, J09 and sublevels 1, .1A, and .1B, J10.0, J10.1, J10.2, J11.1, J11.2, J11.8, J12.0, J12.1, J12.2, J12.3, J12.8, J12.9, J13 and sublevels .9, .9A, and .9B, J14 and sublevels .9, .9A, and .9B, J15 and sublevels .0, .1, .2, .3, .4, .5, .6, .7, .8, and .9, J16.0, J16.8, J17 and sublevels .0, .1, .2, .3, and .8, J18.0, J18.1, J18.2, J18.8, J18.9, J20.0, J20.1, J20.2, J20.3, J20.4, J20.5, J20.6, J20.7, J20.8, J20.9, J21.0, J21.1, J21.8, J21.9, J22 and sublevel J22.9, J40 and sublevel J40.9, U07.1, U07.2) as a primary or secondary diagnosis code. |
| RSV-related prescribed systemic antibiotics | Time to first prescription of systemic antibiotics defined preceded by an RSV-coded hospitalization or by a laboratory-confirmed RSV-positive test identified in MiBa, which must have been recorded within 28 days prior to or 48 hours after the RSV-related event (date of discharge or date of RSV-positive test). Assessed from index date + 14 days until end of follow-up. | At least one prescription of one of the following ATC codes (including sublevels): J01, J02, preceded by an RSV-coded hospitalization or by a laboratory-confirmed RSV-positive test identified in MiBa (i.e., recorded within 28 days prior to or 48 hours after the RSV-related event). |
| RSV-related prescribed inhalers | Time to first prescription of prescribed inhalers defined preceded by an RSV-coded hospitalization or by a laboratory-confirmed RSV-positive test identified in MiBa, which must have been recorded within 28 days prior to or 48 hours after the RSV-related event (date of discharge or date of RSV-positive test). Assessed from index date + 14 days until end of follow-up. | At least one prescription of one of the following ATC codes (including sublevels): R03A, R03BB, R03AL01-07, R03BA, R03AK, R03AL08-09, R03AL11-12, preceded by an RSV-coded hospitalization or by a laboratory-confirmed RSV-positive test identified in MiBa (i.e., recorded within 28 days prior to or 48 hours after the RSV-related event). |
| RSV-related prescribed systemic steroids | Time to first prescription of prescribed systemic steroids preceded by an RSV-coded hospitalization or by a laboratory-confirmed RSV-positive test identified in MiBa, which must have been recorded within 28 days prior to or 48 hours after the RSV-related event (date of discharge or date of RSV-positive test). Assessed from index date + 14 days until end of follow-up. | At least one prescription of one of the following ATC codes (including sublevels): H02A, H02B, preceded by an RSV-coded hospitalization or by a laboratory-confirmed RSV-positive test identified in MiBa (i.e., recorded within 28 days prior to or 48 hours after the RSV-related event). |
| Non-invasive ventilation or mechanical ventilation | Time to first inpatient or outpatient contact with ventilation. Assessed from index date + 14 days until end of follow-up. | Inpatient or outpatient contact with a procedure classified with the following procedure codes: BGDA1, BGDA0, BGDA3. |

A&E, accident and emergency; ARI, acute respiratory infection; ATC, Anatomical Therapeutic Chemical; COPD, chronic obstructive pulmonary disease; ICD-10, International Classification of Diseases, Tenth Revision; ICU, intensive care unit; LRTD, lower respiratory tract disease; MiBa, Danish Microbiology Database; RSV, respiratory syncytial virus.

### **Supplementary Figure S1**. Adjuvanted RSVPreF3 uptake among individuals aged ≥60 years with COPD during the seasons 2024/25 and 2025/26 and monthly distribution, overall and stratified by relevant subgroups

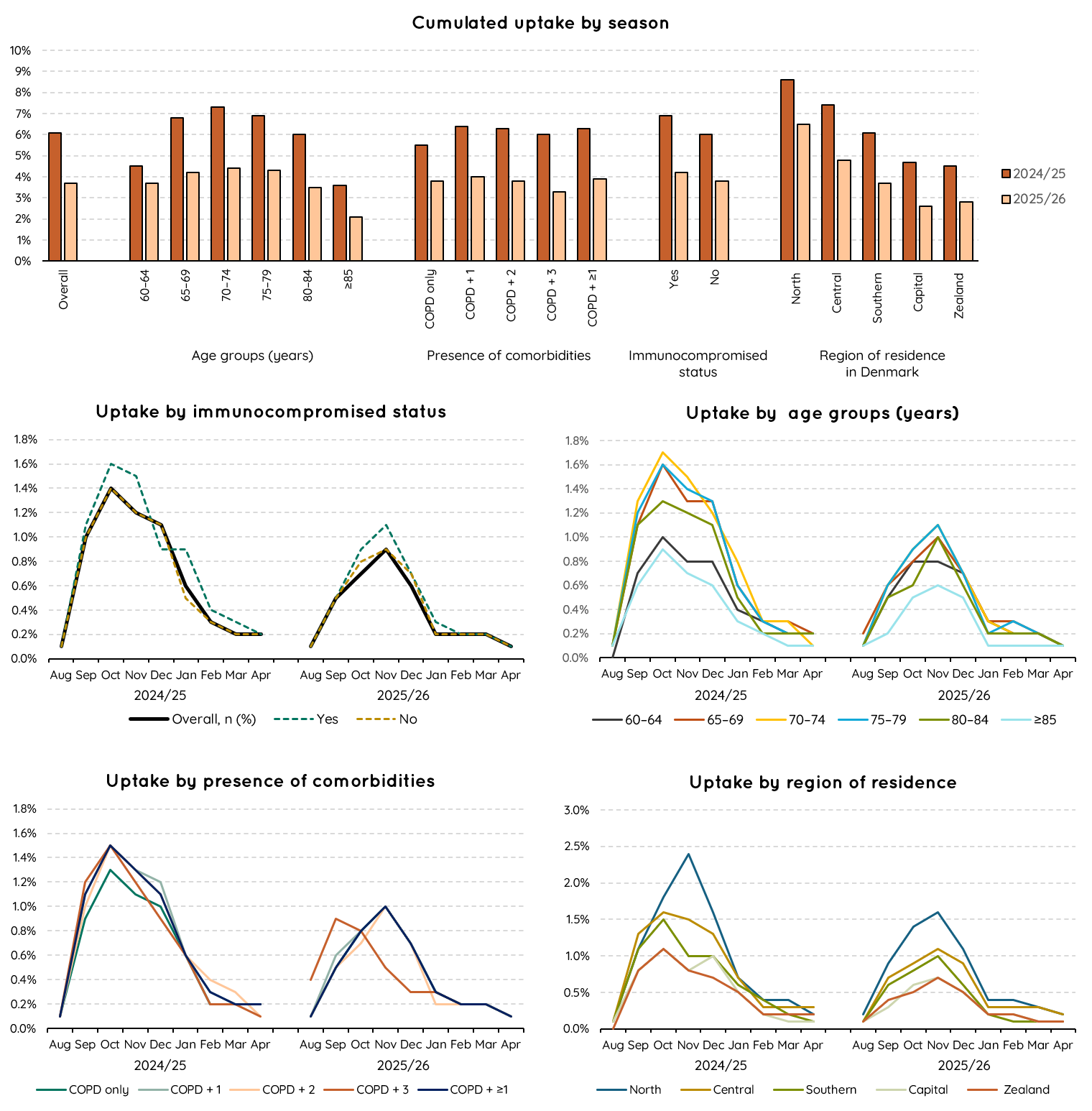

COPD, chronic obstructive pulmonary disease; RSVPreF3, adjuvanted RSV prefusion F protein subunit.

[ALT text: One bar graph depicting the cumulated vaccine uptake by season, and a series of four line graphs showing the uptake by month for patients based on their immunocompromised status, age group, number of comorbidities other than COPD, and region of residence]

### **Supplementary Table S2.** Estimated one-season effectiveness of adjuvanted RSVPreF3 vaccine against RSV hospitalizations and other RSV-specific endpoints among individuals aged ≥60 years living with COPD, stratified by season

|  |  | **2024/25 season** | | **2025/26 season** | |
| --- | --- | --- | --- | --- | --- |
|  |  | Vaccinated | Matched unvaccinated | Vaccinated | Matched unvaccinated |
| **RSV hospitalization (by definition)** |  |  |  |  |  |
| Narrower^a^ | Events, n | 0 | 43 | 1–4 | 32 |
|  | Follow-up, person-years | 3,582 | 13,137 | - | 7,218 |
|  | Incidence rate (95% CI), events per 100,000 PY | 0  (0; 84) | 327  (237; 441) | - | 443  (303; 626) |
|  | Vaccine effectiveness (95% CI), % | 100.0%  (74.5; 100.0) | (ref) | 54.1–88.5%  (-5.0–45.6; 84.3–99.4) | (ref) |
| Intermediate^b^ | Events, n | 1–4 | 56 | 1–4 | 34 |
|  | Follow-up, person-years | - | 13,135 | - | 7,217 |
|  | Incidence rate (95% CI), events per 100,000 PY | - | 426  (322; 554) | - | 471  (326; 658) |
|  | Vaccine effectiveness (95% CI), % | 73.8–93.5%  (40.1–68.9; 91.1–99.7) | (ref) | 56.8–89.2%  (1.2–48.8; 85.3–99.4) | (ref) |
| Broader^c^ | Events, n | 1–4 | 68 | 1–4 | 46 |
|  | Follow-up, person-years | - | 13,132 | - | 7,214 |
|  | Incidence rate (95% CI), events per 100,000 PY | - | 518  (402; 657) | - | 638  (467; 851) |
|  | Vaccine effectiveness (95% CI), % | 78.4–94.6%  (50.7–74.4; 92.6–99.7) | (ref) | 68.1–92.0%  (27.0–62.2; 89.1–99.6) | (ref) |
| **RSV-LRTD hospitalization^d^** | Events, n | 0 | 14 | 0 | 14 |
|  | Follow-up, person-years | 3,582 | 13,143 | 1,967 | 7,221 |
|  | Incidence rate (95% CI), events per 100,000 PY | 0  (0; 84) | 107  (58; 179) | 0  (0; 152) | 194  (106; 325) |
|  | Vaccine effectiveness (95% CI), % | 100.0%  (21.5; 100.0) | (ref) | 100.0%  (21.4; 100.0) | (ref) |
| **RSV-coded secondary care contact^e^** | Events, n | 0 | 48 | 1–4 | 35 |
|  | Follow-up, person-years | 3,582 | 13,135 | - | 7,217 |
|  | Incidence rate (95% CI), events per 100,000 PY | 0  (0; 84) | 365  (269; 485) | - | 485  (338; 675) |
|  | Vaccine effectiveness (95% CI), % | 100.0%  (77.1; 100.0) | (ref) | 58.1–89.5%  (4.0–50.3; 85.7–99.5) | (ref) |
| **RSV-coded hospitalization with an RSV-positive laboratory test^f^** | Events, n | 0 | 43 | 1–4 | 30 |
|  | Follow-up, person-years | 3,582 | 13,137 | - | 7,218 |
|  | Incidence rate (95% CI), events per 100,000 PY | 0  (0; 84) | 327  (237; 441) | - | 416  (281; 593) |
|  | Vaccine effectiveness (95% CI), % | 100.0%  (74.5; 100.0) | (ref) | 51.1–87.8%  (-12.0–42.0; 83.3–99.4) | (ref) |
| **All-cause hospitalization with an RSV-positive laboratory test^f^** | Events, n | 1–4 | 78 | 1–4 | 51 |
|  | Follow-up, person-years | - | 13,130 | - | 7,213 |
|  | Incidence rate (95% CI), events per 100,000 PY | - | 594  (470; 742) | - | 707  (527; 930) |
|  | Vaccine effectiveness (95% CI), % | 81.2–95.3%  (57.0–77.7; 93.6–99.8) | (ref) | 71.2–92.8%  (34.2–65.9; 90.2–99.6) | (ref) |
| **RSV-positive laboratory test** | Events, n | 1–4 | 101 | 1–4 | 62 |
|  | Follow-up, person-years | - | 13,124 | - | 7,211 |
|  | Incidence rate (95% CI), events per 100,000 PY | - | 770  (627; 935) | - | 860  (659; 1,102) |
|  | Vaccine effectiveness (95% CI), % | 85.5–96.4%  (66.8–82.8; 95.0–99.8%) | (ref) | 76.3–94.1%  (45.9–71.9; 91.9–99.7) | (ref) |

^a^RSV-coded hospitalization

^b^RSV-coded hospitalization or ARI-coded hospitalization with an RSV-positive laboratory test

^c^RSV-coded hospitalization or ARI-coded hospitalization with an RSV-positive laboratory test or COPD exacerbation coded hospitalization with an RSV-positive laboratory test

^d^Inpatient hospital contact registered with RSV-LRTD (J12.1, J20.5, J21.0) as a primary or secondary diagnosis code

^e^Includes inpatient, outpatient or A&E

^f^Laboratory-confirmed RSV-positive test identified in MiBa within 7 days prior to or 48 hours after admission

A&E, accident and emergency; ARI, acute respiratory infection; CI, confidence interval; COPD, chronic obstructive pulmonary disease; LRTD, lower respiratory tract disease; MiBa, Danish Microbiology Database; n, number; PY, person-years; RSV, respiratory syncytial virus.
